# Consistent associations between rare exonic variant burden and child development and cognition in African and European populations

**DOI:** 10.64898/2026.12.15.26370563

**Authors:** Michaela A. O’Hare, Olivia Wootton, Richard Shadwell, Kirsten A. Donald, Ruth Y. Eberhardt, Matthew Mayho, Mary S. Mufford, Vladimir Ovchinnikov, Deborah Plowman, Sara Widaa, Heather J. Zar, Dan J. Stein, Hilary C. Martin, Daniel S. Malawsky

## Abstract

Child development is shaped by genetic and environmental factors, whose contributions can be difficult to disentangle. Although rare genetic variants contribute to general cognitive development in European-ancestry cohorts, their role in African populations and in populations living in adverse environmental contexts remain underexplored. Here, we examined associations between damaging rare exonic variant burden (RVB), weighted by genic constraint (S_het_), and developmental and cognitive outcomes at age six years in 843 mother-child dyads from the Drakenstein Child Health Study, a population-based birth cohort study in South Africa. Both the locally developed Early Learning Outcomes Measure (ELOM), and the internationally developed Wechsler Preschool and Primary Scale of Intelligence (WPPSI-IV), were associated with RVB, explaining 0.94% and 1.04% of outcome variance, respectively. Effect sizes were comparable across assessments (β_RVB-ELOM_ = −1.47, *P* = 3.20 × 10^−3^; β_RVB-WPPSI_ = −1.54, *P* = 2.80 × 10^−3^) and remained stable after adjustment for maternal RVB and environmental factors, including household income, education, and prenatal smoking and alcohol use. Our findings are consistent with those on child cognitive performance in a British birth cohort (β_RVB-WPPSI_ = −1.13). Despite differences in genetic ancestry, environmental context, and assessment tools, these findings suggest that rare variant burden contributes consistently to child development, supporting the potential generalisability of its effects across diverse populations.

## Introduction

Child development encompasses motor, language, and cognitive domains, with cognitive development predicting important life outcomes, including health and socioeconomic outcomes^1–4^. Variation in child development has a substantial genetic basis with contribution from both rare and common genetic variation^5–8^. Damaging rare exonic variants contribute substantially to rare neurodevelopmental disorders^9^ and, separately, explain approximately 1-3% of the variance in cognitive performance in the general population^6,7^. Variation in child development has also been shown to be associated with several environmental correlates, spanning prenatal and perinatal exposures, as well as socioeconomic circumstances including parental employment, household income, and parental educational attainment (EA)^10–16^.

The contribution of genetic and environmental factors to child development is difficult to disentangle in common cohort designs. In particular, associations between parental characteristics and offspring outcomes may be ‘genetically confounded’ because parental traits can influence the rearing environment while also reflecting genetic variation transmitted to the child relevant to both the aforementioned parental traits and the child outcome of interest^17^. Parental EA, for example, may influence both the cognitive environment provided to a child, but also reflect the parental genetic predisposition to cognitive ability that is inherited by the child. Thus, observed associations between parental traits and child development may reflect both genetic and environmental pathways, motivating the need to study them jointly.

Most research on the genetic architecture of child development and cognition has been conducted in populations of European genetic ancestry living in high income countries, limiting the generalisability of these findings. This is particularly important because genetic architecture may differ across ancestry groups, and the contribution of rare variants to child development may be one such difference^18,19^. Moreover, the phenotypic effects of genetic variation may be influenced by the environment through gene-by-environment interactions^20^; for example, environmental adversity could modify the effect of a rare variant on child development. Environmental circumstances may also alter the contribution of genetic variation relative to environmental influences; the heritability of cognitive ability, for example, has been hypothesised to decrease under conditions of socioeconomic disadvantage, though evidence remains mixed^26–33^. Whether rare genetic variants contribute to child development similarly across populations differing in genetic ancestry and environmental context remains unclear.

Here, we investigated the contribution of exome-wide predicted loss-of-function rare variant burden (RVB) to child developmental and cognitive outcomes at age six years in the Drakenstein Child Health Study (DCHS)^21^. The DCHS is a birth cohort of South African children with Black African and Admixed ancestries, the latter of which is among the most admixed populations globally, with these individuals representing a combination of Khoe-San and Bantu-speaking African populations, with European, Southeast Asian and East Asian ancestries^22–24^. This cohort was sampled from communities that experienced systemic marginalisation under apartheid and continue to face substantial socioeconomic disadvantage. These communities are characterised by low parental EA and substantial exposure to environmental stressors associated with poor child development, providing an opportunity to examine genetic associations in underrepresented ancestry groups in a markedly different environmental context from that represented in most previous studies.

We calculated RVB as done in Malawsky et al.^7^, enabling comparison with cognitive performance association findings from European-ancestry participants from the Avon Longitudinal Study of Parents and Children (ALSPAC), a British birth cohort. We assessed associations between RVB and child development using both the Wechsler Preschool and Primary Scale of Intelligence, fourth edition, full-scale intelligence quotient (WPPSI-IV_FSIQ_), a measure developed and widely used in high-income settings^25^, and the Early Learning Outcomes Measure (ELOM), developed in South Africa as a school-readiness assessment for the local context^26^. We then compared genetic associations with those of prenatal and perinatal exposures and socioeconomic indicators, and tested whether RVB associations were independent of these factors.

## Results

Our primary analyses investigated the associations of developmental and cognitive outcomes with the exome-wide RVB of rare predicted loss of function (pLoF) variants, weighted by genic constraint (RVB_pLoF_, see Methods), in South African children aged six years from the DCHS. Given the appreciable rates of phenotypic missingness (**Table 1**), we imputed missing outcome measures using a range of demographic and cognitive measures as done in previous genetic studies of cognitive ability^7,27^. We performed all analyses on both pre- and post-imputation child developmental and cognitive measurements (observed values only, and observed combined with imputed values, respectively), with only post-imputation results reported in the main text; pre-imputation results are provided in the Supplementary Material. Results were largely concordant between the two unless otherwise specified. As we did not detect a significant association between RVB_pLoF_ and self-reported ethnicity (β = 0.027, *P* = 0.0634) we did not stratify analyses by genetically inferred ancestry to retain higher statistical power.

**Table 1:** Descriptive statistics of participants in the Drakenstein Child Health Study (*n* = 843 mother-child dyads). Maternal educational attainment is grouped based on the South African schooling system as below, where primary, secondary and tertiary education typically correspond to ages ≤13, 14-18, ≥19 years, respectively. Total assets refers to the count of access to various socioeconomic indicators, e.g. running water and electricity (see Methods).

| **Variable** |  | **Median (IQR) or n (%)** | **Missing n (%)** |
|---|---|---|---|
| **Child demographics** |  |  |  |
| Sex | Female | 415 (49.2%) | - |
| Ethnicity | Black African | 448 (53.1%) | - |
|  | Mixed Ancestry | 395 (46.9%) |  |
| **Environmental exposures** |  |  |  |
| Maternal age at time of child’s birth (years) |  | 26 (22, 31) | - |
| Gestational age at delivery (weeks) |  | 39 (38, 40) | - |
| Preterm birth | Term (>=37 weeks) | 723 (85.8%) | - |
|  | Preterm (<37 weeks) | 120 (14.2%) |  |
| Prenatal alcohol exposure | Not exposed | 700 (86.7%) | 36 (4.3%) |
|  | Exposed | 107 (13.3%) |  |
| Prenatal maternal tobacco smoking | Not exposed | 593 (70.3%) | - |
|  | Exposed | 251 (29.7%) |  |
| Maternal educational attainment | Primary | 62 (7.4%) | 1 (0.1%) |
|  | Some secondary | 461 (54.8%) |  |
|  | Completed secondary | 274 (32.5%) |  |
|  | Any tertiary | 45 (5.3%) |  |
| Parental employment | Not working | 423 (50.2%) | - |
|  | Working | 420 (49.8%) |  |
| Household income | <1,000 ZAR/month | 284 (33.7%) | - |
|  | 1,000-5,000 ZAR/month | 445 (52.8%) |  |
|  | >5,000 ZAR/month | 114 (13.5%) |  |
| Total assets count |  | 7 (5, 8) | - |
| **Developmental and cognitive outcomes** |  |  |  |
| ELOM total score |  | 67.5 (56.9, 74.5) | 388 (45%) |
| Age at ELOM assessment (months) |  | 78 (77, 78) | - |
| WPPSI-IV<sub>FSIQ</sub> score |  | 72 (66, 77) | 395 (45.8%) |
| Age at WPPSI-IV assessment (months) |  | 78.2 (76, 78.2) | - |

The analytic sample comprised 843 children with Black African (53.1%) and Mixed Ancestry (46.9%) self-reported ethnicity (**Table 1**). Most households (86.5%) were reported to earn under 5,000 ZAR (∼300 USD) per month, over half of mothers (62.2%) reported not having completed secondary education, and roughly half of parents (50.2%) were reported as being unemployed at the time of pregnancy (**Table 1**, see Methods for full descriptions of measures). Maternally-reported prenatal alcohol consumption and tobacco smoking had notable prevalences of 13.3% and 29.7%, respectively. Children were assessed at a median age of 78 months with median and interquartile ranges of 67.5 [56.9-74.5] and 72 [66-77] for ELOM and WPPSI-IV, respectively (**Table 1**).

Given the complex profile of socioeconomic variables and environmental exposures, we sought to characterise their correlation structure (**Fig. 1a**). Maternal EA had the most pairwise significant correlations (**Fig. 1b-g**). Beyond its association with maternal EA, total asset count was also associated with employment status and household income, and prenatal maternal tobacco smoking was associated with both maternal age and prenatal alcohol exposure (**Fig. 1a**, Supplementary Table 1). Prenatal alcohol exposure only showed associations with maternal EA and prenatal maternal tobacco smoking (**Fig. 1a**, Supplementary Table 1). Thus, several exposures that have been reported to be associated with child development^10–15^ displayed substantial co-occurrence with one another, highlighting their need to be jointly assessed.

**Fig. 1:**
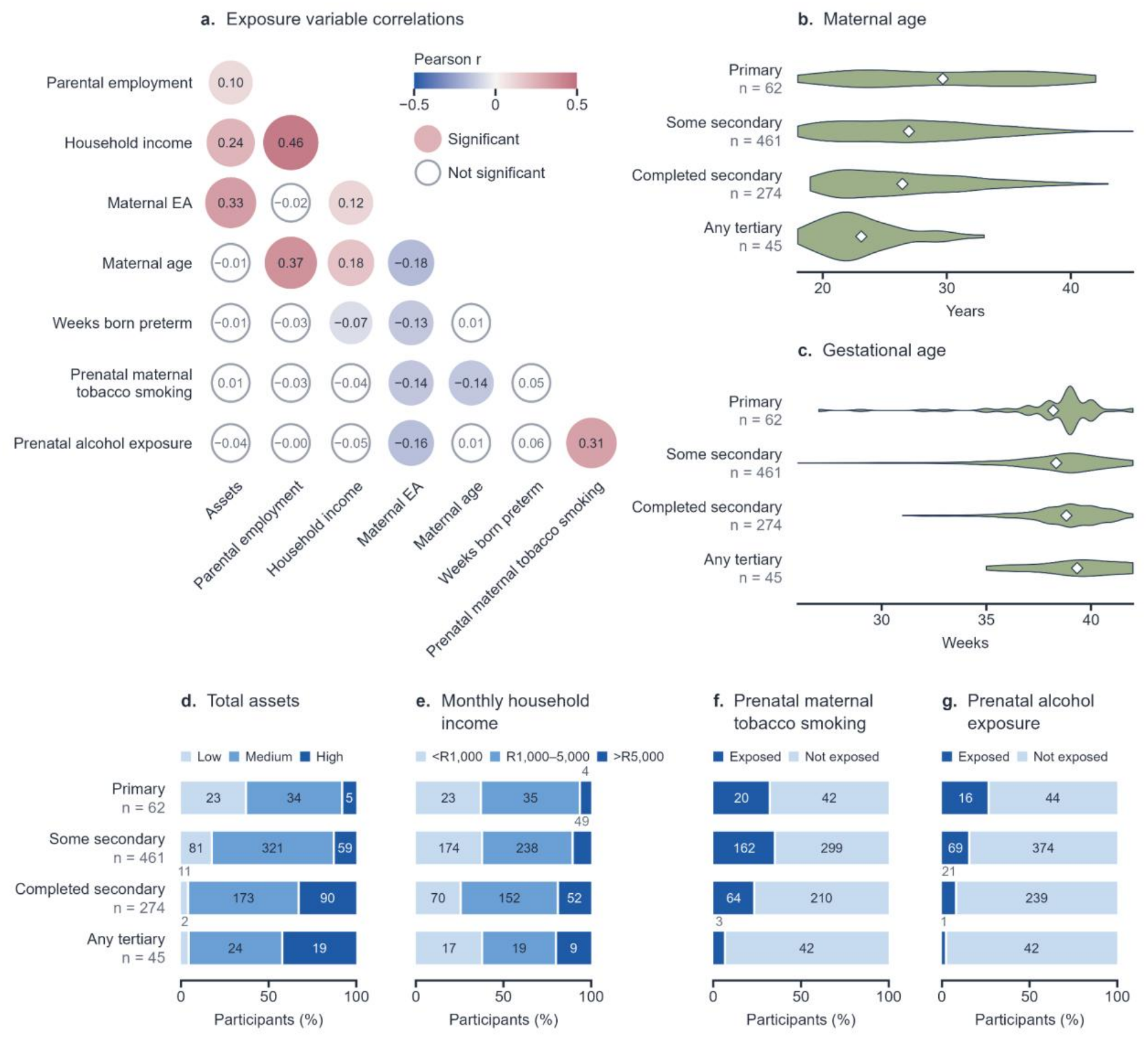
Descriptive statistics of participants from the Drakenstein Child Health Study (*n* = 843 mother-child dyads). **a**) Correlations between exposure variables. Figures inside circles represent Pearson’s correlation coefficients and filled circles indicate significant (*P* < 0.05) correlations (Supplementary Table 1 for exact figures). **b**-**g**) Relationships between exposure variables significantly associated with maternal educational attainment, where, for **b** and **c**, white diamonds represent the means and, for **d** to **g**, X axes represent full proportions of each maternal educational attainment category and inset numbers represent individual counts. **b**) Maternal age (years). **c**) Gestational age (weeks). **d**) Total assets (count of access to various socioeconomic indicators, categorised into low (0-4), medium (5-8) and high (9-13) for this figure). **e**) Monthly household income. **f**) Prenatal maternal tobacco smoking. **g**) Prenatal alcohol exposure.

### Developmental and cognitive measures

The WPPSI-IV is one of the most widely-used cognitive assessments globally in both clinical and research contexts^28,29^, making it a useful tool of comparison between other studies. Throughout the study, we compared our findings on WPPSI-IV_FSIQ_ to that of Malawsky et al.^7^, where we previously assessed the association between RVB_pLoF_ and WPPSI-IV_FSIQ_ performance in the British cohort ALSPAC. The WPPSI-IV was, however, developed and normed in the US and has been used most often in US and European populations, which differ markedly from the South African context, including its substantial sociodemographic and ethnolinguistic diversity. The ELOM, by contrast, was developed and standardised specifically for the South African context, assessing developmental readiness for Grade R (the reception year of South African schooling) in children aged 50-69 months^26^. The correlation between observed ELOM total and WPPSI-IV_FSIQ_ scores in the current study is moderate (*r* = 0.544, *P* = 7.63 × 10^−32^).

We next sought to characterise associations between the developmental and cognitive outcomes and environmental exposures. ELOM items were designed to limit confounding due to socioeconomic and ethnolinguistic differences, though not potentially real developmental differences across socioeconomic strata^26^. ELOM total scores showed no association with parental employment (β = 0.05, *P* = 0.12), nominal associations with household income (β = 0.07, *P* = 0.03) and total assets (β = 0.09, *P* = 0.01), and a significant association with maternal EA (β = 0.14, *P* = 1 × 10^−4^). WPPSI-IV_FSIQ_ performance showed no association with household income (β = 0.06, *P* = 0.10), a nominal association with parental employment (β = 0.08, *P* = 0.02), and significant associations with total assets (β = 0.20, *P* = 2 × 10^−8^) and maternal EA (β = 0.14, *P* = 1.31 × 10^−10^)(Supplementary Table 5).

### Rare variant burden associations with developmental and cognitive outcomes

We investigated the associations between RVB_pLoF_ and child development and cognitive performance in 843 mother-child dyads from the DCHS, a South African birth cohort characterised by ancestral diversity and socioeconomic disadvantage. Using newly generated blended genome exome sequence data, we quantified associations between damaging rare variants and developmental and cognitive outcomes using RVB_pLoF_ (see Methods). We then compared our findings to those reported by Malawsky et al.^7^ in British birth cohorts to assess the consistency of associations across populations. We also calculated an equivalent score for synonymous rare variants (RVB_synonymous_) as a negative control.

In minimally adjusted regressions, RVB_pLoF_ was negatively associated with ELOM total scores (β = −1.47, *P* = 0.0032) (**Fig. 2** and Supplementary Table 2 for post-imputation; Supplementary Fig. 1 and Supplementary Table 3 for pre-imputation), of which the cognitively loaded domains, rather than motor skills, were the predominant drivers of the association (Supplementary Note 1, Supplementary Table 4). Child RVB_pLoF_ was also negatively associated with WPPSI-IV_FSIQ_ performance (β = −1.54, *P* = 0.0028). RVB_synonymous_ showed no association with developmental or cognitive outcomes in any model (**Fig. 2**, Supplementary Tables 2 and 3).

**Fig. 2:**
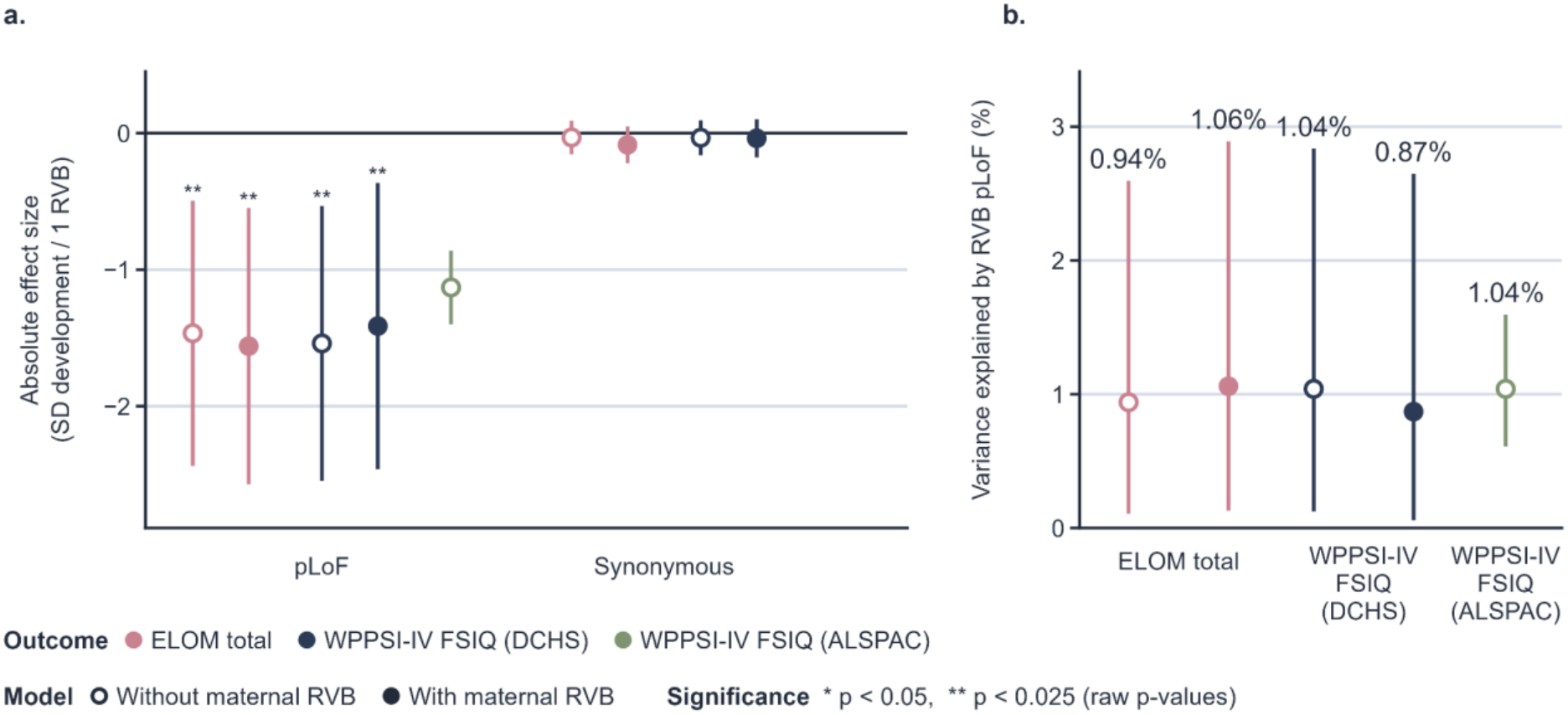
Associations between rare variant burden (RVB) and child developmental and cognitive measures. Absolute effect sizes and variance explained by RVB in developmental and cognitive outcomes (post-imputation) in the current Drakenstein Child Health Study cohort and British birth cohort (ALPSAC, Malawsky et al.^7^) **a**) Absolute effects of RVB stratified by variant class and **b**) variance explained by RVB_pLoF_. Open and filled symbols indicate models excluding and including maternal RVB_pLoF_, respectively. * *P* < 0.05, ** *P* < 0.05/2. See Supplementary Fig. 1 for pre-imputation results.

The absolute effect sizes of RVB_pLoF_ on ELOM total and WPPSI-IV_FSIQ_ scores in the current study were not significantly different to each other (*Δ*β = 0.0746; *P* = 0.89, bootstrap resampling individuals with replacement, 2000 iterations), or to WPPSI-IV_FSIQ_ scores reported in Malawsky et al.^7^ (**Fig. 2**) (β_WPPSI ALSPAC_ = −1.13; *Δ*β_ELOM - WPPSI ALSPAC_ *=* −0.3357, *z_ELOM −WPPSI ALSPAC_* = −0.653, *P_ELOM - WPPSI ALSPAC_* = 0.51; *Δ*β_WPPSI DCHS - WPPSI ALSPAC_ *=* −0.4103, *z_WPPSI DCHS −WPPSI ALSPAC_* = −0.771, *P_WPPSI DCHS - WPPSI ALSPAC_* = 0.44). Quantile regressions showed that the associations between RVB_pLoF_ and each developmental or cognitive outcome did not differ significantly between the 20th, 50th and 80th percentiles (all pairwise *P* > 0.05; Supplementary Note 2, Supplementary Fig. 2). We therefore found no evidence of the stronger lower-tail association reported by Malawsky et al.^7^, though this may be due to the limited power of the current study or floor effects.

The variance explained by RVB_pLoF_ in ELOM total and WPPSI-IV_FSIQ_ scores in the minimally adjusted regressions was 0.94% and 1.04%, respectively, similar to that explained by RVB_pLoF_ for WPPSI-IV_FSIQ_ (1.04%) in ALSPAC^7^ (**Fig 2**.). In sum, both the absolute effect sizes of and variance explained by rare variants on standardised developmental and cognitive measures were consistent with that in British birth cohorts, consistent with no amplification or attenuation of genetic effects (i.e. no cross-ancestry effect heterogeneity) and no inflation of the non-genetic contributors to variance in development relative to in British birth cohorts.

Genetic associations can arise due to direct genetic effects, genetic nurture, and other sources of confounding. One way to distinguish direct genetic effects from genetic nurture is by jointly regressing phenotypes on both the offspring and parental genotypes (trio models). This cohort lacks paternal genetic data and so we cannot fit full trio models; instead, we included maternal RVB_pLoF_ as a partial correction for potential genetic nurture effects and other sources of confounding. Both associations between RVB_pLoF_ and developmental and cognitive outcomes remained robust after adjusting for maternal RVB_pLoF_, suggesting that they are not solely explained by genetic nurture via maternal rare variants (**Fig. 2** and Supplementary Table 2 for post-imputation; Supplementary Fig. 1 and Supplementary Table 3 for pre-imputation).

### Relative contributions of genetic and other factors to developmental and cognitive outcomes

Many environmental exposures have previously been shown to be associated with developmental and cognitive outcomes^10–15^. We thus wanted to assess whether RVB_pLoF_ contributes independently of environmental exposures, particularly given the elevated prevalence of various adverse environmental exposures in the current cohort. We analysed associations between maternal age, weeks born preterm (gestational age at delivery relative to 37 weeks, e.g. 36 weeks = 1 week preterm), prenatal maternal tobacco smoking and alcohol exposure and socioeconomic factors, including household income, total assets, parental employment, and maternal EA with ELOM total and WPPSI-IV_FSIQ_ scores (see Methods). We considered both minimally adjusted regressions, where phenotypes are regressed on each exposure plus covariates separately, as well as fully adjusted regressions, where phenotypes are regressed on all genetic and environmental variables in a joint model.

In the minimally adjusted regressions, household income and total assets showed nominally positive associations (0.05 > *P* > 0.05/16), whereas maternal EA and weeks born preterm showed significant associations (*P* < 0.05/16) with ELOM total scores (**Fig. 3**, Supplementary Table 5 and 6 for post- and pre-imputation, respectively). Weeks born preterm and prenatal maternal tobacco smoking were nominally negatively associated, and parental employment nominally positively associated with WPPSI-IV_FSIQ_ performance, whereas prenatal alcohol exposure and total assets and maternal EA were significantly associated.

**Fig. 3:**
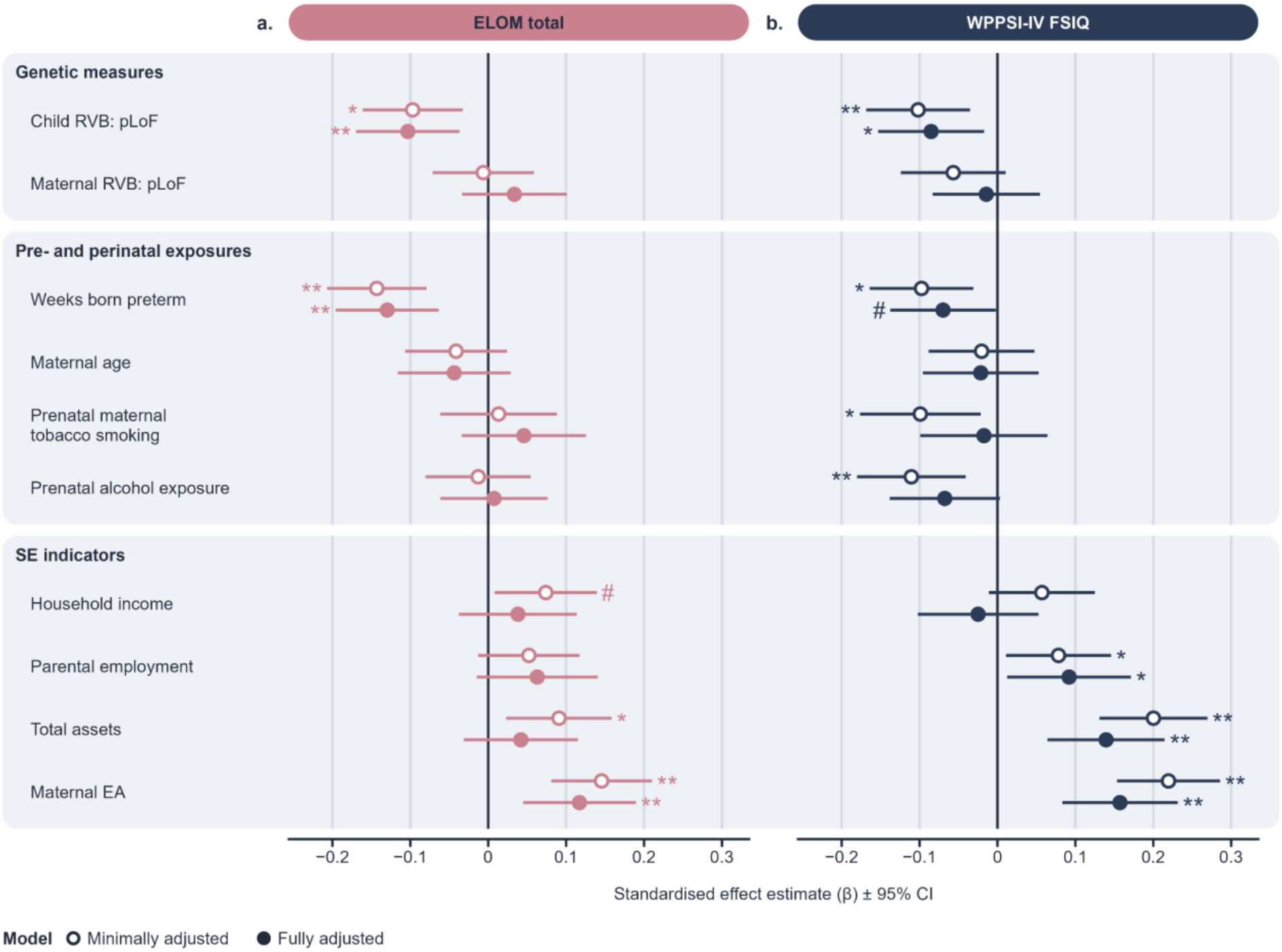
Effects of genetic and environmental predictors from minimally and fully adjusted models on developmental and cognitive outcomes (post-imputation). Standardised effects and 95% confidence intervals for associations with a) ELOM total scores and b) WPPSI-IV_FSIQ_ performance in *n* = 843 mother-child dyads from the Drakenstein Child Health Study. Open and filled symbols indicate minimally and fully adjusted models, respectively. # *P* < 0.05. * *P* < 0.05/2. ** *P* < 0.05/16. See Supplementary Fig. 3 for pre-imputation results.

In the fully adjusted regressions, the associations between child RVB_pLoF_ and outcomes on both tools remained robust after controlling for the other genetic and environmental exposures. This is consistent with findings from Malawsky et al.^7^ where we showed that, in British birth cohorts, RVB_pLoF_ contributed independently of parental education, preterm birth, and maternal prenatal health to child cognitive performance. Weeks born preterm and maternal EA retained their significant associations with ELOM total scores (**Fig. 3**, Supplementary Table 5). In contrast, the nominal associations with total assets and household income were no longer significant, suggesting that these associations may have reflected their correlation with potentially more directly related exposures, such as maternal EA (or the inherited genetic variants being tagged by maternal EA).

Weeks born preterm and parental employment met the significance threshold in the fully adjusted regressions with WPPSI-IV_FSIQ_, having shown nominal associations in the minimally adjusted environmental models (Fig. 3). Associations of total asset count and maternal EA with WPPSI-IV_FSIQ_ also remained significant. Together, these findings suggest that weeks born preterm, total assets, parental employment and maternal EA may capture exposures that contribute independently to variation in WPPSI-IV_FSIQ_ performance, whether through environmental effects or genetic confounding. Conversely, the attenuation of the associations of prenatal maternal tobacco smoking and alcohol exposure with WPPSI-IV_FSIQ_ scores, suggests that these may have been partly attributable to their correlation with other, more directly related socioeconomic or environmental exposures measured in this cohort. This interpretation warrants caution, particularly for prenatal alcohol exposure. Heavy prenatal alcohol consumption is associated with neurobehavioral impairment in offspring, demonstrated in fetal alcohol spectrum disorders^30^. However, evidence for the effects of low-to-moderate consumption is considerably more mixed ^31^. Thus, the attenuation observed here is in keeping with the mixed evidence in the existing literature, although limited statistical power to detect an independent association cannot be excluded.

In the fully adjusted regressions, 17.6% of the total variance in ELOM total scores was explained by all available predictors, with RVB_pLoF_ explaining 1.06% and weeks born preterm and maternal EA explaining 1.68% and 1.37%, respectively (**Fig. 3**, Supplementary Table 5). Of the total variance in WPPSI-IV_FSIQ_ performance, 13.2% was explained by all available predictors, with RVB_pLoF_ explaining 0.72%, and weeks born preterm and maternal EA explaining 0.49% and 2.47%, respectively. Additionally, total assets and parental employment explained 1.95% and 0.85%, respectively, of the variance of WPPSI-IV_FSIQ_ performance. RVB_pLoF_ contributions to ELOM total and WPPSI-IV_FSIQ_ scores were not significantly different from each other (*ΔR*^2^ = 0.0034; *P* = 0.44, bootstrap resampling individuals with replacement, 2000 iterations), nor from that of WPPSI-IV_FSIQ_ scores in the conditional models from Malawsky et al.^7^ (*R^2^_WPPSI ALSPAC_* = 0.0091; Δ*R^2^_ELOM - WPPSI ALPSAC_* = 0.0015, *z_ELOM - WPPSI ALSPAC_* = 0.188, *P_ELOM - WPPSI ALSPAC_* = 0.85; *ΔR^2^*_WPPSI DCHS - WPPSI ALSPAC_ *=* −0.0018, *z_WPPSI DCHS - WPPSI ALSPAC_* = −0.256, *P_WPPSI DCHS - WPPSI ALSPAC_* = 0.80), explaining approximately 1% of the variance. Taken together, these findings indicate that RVB_pLoF_ is robustly associated with child developmental and cognitive outcomes, and this association holds whether development was assessed using locally or internationally normed instruments. Moreover, the convergence between these results and those of Malawsky et al.^7^ suggests that RVB_pLoF_ contributes a consistent ∼1% of the variance to child development and cognitive performance, independent of the severity of environmental exposure or genetic ancestry.

## Discussion

Our findings show that the exome-wide burden of rare loss-of-function variants was significantly negatively associated with child development and cognitive outcomes in a South African cohort, explaining around 1% of the phenotypic variance of two measures. These estimates remained significant after controlling for maternal genetic and sociodemographic factors and prenatal exposures, suggesting the associations were independent of several potential confounders.

The consistency of these findings with those of Malawsky et al.^7^, despite differences in ancestry composition between the cohorts, is in keeping with previous work suggesting that RVB effects, particularly at the gene level, may be broadly similar across ancestries^32–35^. Our results are also supportive of an emerging body of evidence supporting the hypothesis that portability of effect estimates across ancestries is significantly improved when analysing associations estimated using causal variants. Due to the burden score construction relying on predicted loss of function variants, it is more likely that the scoring is based on variants with causal effects, which have been shown to be largely shared across populations for both rare and common variants^33,36^.

Beyond ancestry, the similarity in both the raw RVB effect estimates and the proportion of phenotypic variance explained across the South African and British cohorts is informative for considering the role of environmental context. Despite the seemingly more adverse environmental conditions in the South African cohort (e.g. 14% born preterm in DCHS versus 6% in ALSPAC^37^; 23.7% of maternal depression during pregnancy in DCHS^38^ versus 13.9% in ASLPAC^39^; 33% reporting intimate partner violence during pregnancy in DCHS^40^ versus 5.1% in ASLPAC^41^), RVB explained a similar proportion of phenotypic variance in both cohorts (**Fig. 2**). If environmental factors accounted for a substantially greater proportion of phenotypic variance in the South African cohort or if adverse environments suppress genetic effects on cognitive development, as has been previously hypothesised^42–44^, holding all else equal, we would expect RVB to explain a smaller proportion of variance in this cohort. The similarity we observed is therefore consistent with environmental factors contributing a similar proportion of variation across the two settings and, consequently, with similar heritability. This interpretation is consistent with Yengo et al.^45^, who reported largely concordant heritability estimates across ancestry groups for a range of complex traits. However, the inference of similar heritability remains indirect, as the comparison assumes similar reliabilities of the developmental assessments across cohorts and that the burden score captures a similar proportion of total additive genetic variance in each cohort. Our analysis does not directly estimate total heritability or establish the relative contributions of rare or common variants or the fraction of rare variant variance captured by the burden score.

In addition to RVB, maternal EA showed a substantial correlation with developmental and cognitive measures. This also agrees with previous research identifying parental EA as one of the strongest socioeconomic correlates of child development^46^, including in South African cohorts^47^. Several interrelated factors may contribute to this relationship. Cognitive ability and EA are phenotypically^48^ and genetically correlated^49–53^ and rare exonic variants account for only a small fraction of the genetic effects on both EA and cognition^6^. Thus, the association between maternal EA and child measures of development may reflect genetic inheritance of alleles that affect both phenotypes similarly, an example of genetic confounding. In addition, maternal EA has been associated with the level of cognitive stimulation in the home environment^54^, suggesting that parental genetic influences on parental EA may shape child development indirectly through the environment. Maternal EA may therefore capture a combination of genetic and environmental factors that influence child development^54^.

Several additional limitations should be considered when interpreting these findings. First, the WPPSI-IV has not been standardised or extensively validated in South African children or local languages, so it may not be well calibrated to this setting^55^, though this would likely reflect a weaker RVB association with the instrument, which was not observed. We sought to limit the impact of this by standardising the measure within our study sample and by adjusting for socioeconomic status, which may influence test performance through differences in language, schooling and familiarity with test content. However, adjustment for measured socioeconomic status is unlikely to remove all such bias. On the other hand, studies examining WPPSI-IV in other low- and middle-income settings have demonstrated the validity of this instrument, both with and without cultural adaptations^56,57^.

Second, the ELOM includes motor subdomains and therefore does not map directly onto the WPPSI-IV, which is designed to assess cognitive ability^26^. However, ELOM total scores were moderately correlated with WPPSI-IV_FSIQ_ in this cohort, and the cognitive subdomains were the predominant drivers of the observed associations with RVB (Supplementary Table 4). This suggests that the difference in scope had limited influence on our conclusions.

Third, missing phenotypic data (∼45% for each outcome) were imputed, which may have introduced bias. Reassuringly, estimates from observed and imputed data were similar (Supplementary Fig. 1 and 3): point estimates were highly concordant, e.g. β_post-imputation_ = −1.47 and β_pre-imputation_ = −1.43 for child RVB on ELOM total scores; β_post-imputation_ = −1.54 and β_pre-imputation_ = −1.32 for for child RVB on WPPSI-IV_FSIQ_ performance. Fourth, because our data are observational and we could not conduct within-family analyses including fathers, the associations reported here cannot be interpreted causally. Finally, the uncertainty around the estimates limits our ability to determine the exact extent of heterogeneity between cohorts.

Addressing these limitations will require larger cohorts spanning more diverse genetic ancestry groups and environmental contexts, which would increase statistical power and help establish whether our findings generalise. Larger samples would also enable a move from total burden-based analyses to rare variant association studies that identify individual associated genes and variants, allowing the genetic architecture underlying these traits to be examined at a higher resolution across ancestries. Overall, our findings suggest that damaging rare variants make a modest yet significant contribution to child development and cognitive performance across environmental contexts and ancestral backgrounds. The consistency of these contributions across measures and between cohorts differing in ancestry composition and environmental context highlights the importance of considering genetic factors in child development, and motivates further research examining the extent of concordance of genetic effects on complex traits across ancestries and environmental contexts.

## Methods

### Cohort

The full DCHS cohort has been described previously^58^. Briefly, the DCHS is situated in the peri-urban Drakenstein district of the Western Cape, South Africa, and recruited participants from two primary health care clinics: Mbekweni, serving a predominantly isiXhosa-speaking Black African population, and TC Newman, serving a predominantly Afrikaans-speaking Mixed Ancestry community. Both communities share low socioeconomic status and a high burden of psychosocial risk factors, including single-parent households, psychological distress, exposure to violence, HIV, and substance use^59^. Additional challenges prevalent in these settings include high rates of maternal depression, drug and alcohol use, intimate partner violence, and low levels of employment and EA^59^. The population is largely stable with minimal migration, and over 90% of residents rely on the public health system, making these communities broadly representative of similar settings across South Africa and other low- and middle-income countries.

Pregnant women were enrolled in the DCHS between 20 and 28 weeks’ gestation during routine antenatal visits, with prospective follow-up thereafter. Eligibility requirements included being at least 18 years of age, within the specified gestational window, attending one of the two study clinics, and intending to remain in the local area for at least one year. Prior to enrolment, informed consent was obtained in participants’ preferred language (English, Afrikaans, or isiXhosa) by trained community-based study staff, with consent forms clearly outlining the study’s aims, scope, and potential risks and benefits. Mothers provided informed consent at enrolment and were re-consented annually. Consent was done in mother’s preferred language: English, Afrikaans or isiXhosa. The overarching DCHS project and this particular study was approved by the Faculty of Health Sciences, Human Research Ethics Committee, University of Cape Town (401/2009, 080/2025, respectively) and by the Western Cape Provincial Health Research committee.

Enrolment took place between 5 March 2012 and 31 March 2015, during which 1,225 pregnant women joined the DCHS. Of these, 88 (7.2%) were lost to antenatal follow-up, experienced a miscarriage, or had a stillbirth. The remaining 1,137 women delivered 1,143 live infants - including two sets of twins and one set of triplets - between 29 May 2012 and 3 September 2015. Child sex was captured via self-report and corroborated by genetic inference, with those with discordant sex being excluded.

### Developmental and cognitive measures

The full battery of child development and cognitive measures together with details on maternal and family sociodemographics in DCHS are explained elsewhere^21^. In the current study, we investigated the ELOM^26^ and the WPPSI-IV^25^ as indications of child development and cognitive performance, respectively. At community centres near the two clinics, trained research assistants, with the support of trained interpreters, where necessary, administered both assessments in children at six years of age. The assessments were conducted in the children’s home languages: Afrikaans and isiXhosa. Versions of the ELOM are available in these languages and were thus used, while the WPPSI-IV_FSIQ_ was translated using the standard forward and backwards translation method^60^. Study data were collected and managed using REDCap electronic data capture tools hosted at the University of Cape Town61,62.

The WPPSI-IV was developed in the US for children from two years six months to seven years seven months of age^63^. It comprises several subscales which render various index scores. The FSIQ score we investigate here represents a global intellectual functioning derived from six subtests across five areas of cognitive ability (for ages four years zero months to seven years seven months, as in the current study) including verbal comprehension, fluid reasoning, visual-spatial ability, processing speed, and working memory. Raw subtest scores were converted to age-normed scaled scores using the lookup tables in the test manual, the scaled scores were summed, and the sum was converted to a composite FSIQ using a further lookup table. These tables are based on a US normative sample, in which the FSIQ has a mean of 100 and a SD of 15 (range 40-160). The WPPSI-IV has not been standardised for use in South Africa, so South African norms were not available and US norms were used. FSIQ scores are therefore interpreted as positions relative to a US reference sample rather than as calibrated estimates of ability in this population. All analyses here used z-standardised WPPSI-IV_FSIQ_ scores.

The ELOM instrument comprises 23 direct assessment items spanning five domains: cognition and executive functioning, emergent numeracy and mathematics, emergent literacy and language, gross motor development, fine motor coordination and visual motor integration. Raw scores from each item are transformed to scaled scores and summed within each domain (maximum score = 20), which are then further summed to derive ELOM total scores (maximum score = 100). At ages 60-69 months (lower than the median age of this sample of 78 months), scores above 54.66 are considered to be achieving the standard - i.e. whether the children are developmentally ‘on track’^26^.

### Phenotypic imputation

Given the ascertainment biases and power reduction that phenotypic missingness can induce, we imputed missing ELOM total and WPPSI-IV_FSIQ_ scores by leveraging exposure variables as well as other measurements assessed in the children, many of which were conducted at earlier time points. Additional developmental instruments were administered as part of the broader study^21^, though not all were suitable for inclusion in the current study. Some were excluded due to high missingness (>70%), and others did not directly address the research questions of interest in the current study. The measures used for imputation included scores from the Kaufman Assessment Battery for Children (KABC-II), WPPSI-IV (in addition to the subtests included in the FSIQ score), the Peabody Picture Vocabulary Test (PPVT-4), the Bayley Scales of Infant and Toddler Development III, the NIH Toolbox Cognition Battery, the Rey Auditory Verbal Learning Test (RAVLT), the Oral Symbol Digit test, the Wide Range Assessment of Memory and Learning (WRAML-II), the Digit Span task, and the Color Trails Test (CTT-1 and CTT-2). Retaining this broader set allowed the imputation model to draw on shared structure across outcomes as fully as possible. Analyses were conducted on both the observed developmental scores (“pre-imputation”) and on the observed and imputed scores combined (“post-imputation”). The two primary outcomes of interest, ELOM total and WPPSI-IV_FSIQ_, had missingness rates of 50% and 49%, respectively, in the full dataset. Imputation was conducted on the full dataset, including children who did not pass genetic quality control, to make use of all available phenotypic data.

Phenotypic imputation was performed using the SoftImpute algorithm^64^. Variables were separated into covariates and outcomes. Categorical covariates were dummy-encoded (dropping the first level to avoid collinearity), and all variables were standardised to mean = 0 and SD = 1. Covariates were treated as fixed anchors throughout: they were never imputed as targets, and their original values, including any missing entries, were restored exactly after each imputation step. Covariate missingness was therefore not resolved by the imputation procedure.

Hyperparameter selection was conducted via grid search. Rank was varied from 5 to 100 (in increments of 5), and lambda values were derived from the leading singular value of the outcome matrix, computed after replacing missing values with zero (equivalent to the column mean given that outcomes were standardised). For each combination, 10% of observed outcome values were randomly masked per column using a single fixed mask across all grid combinations. SoftImpute^64^ was then fitted using the singular value decomposition method with up to 500 iterations, and accuracy at the masked positions was assessed using Pearson correlation. Final hyperparameters were selected according to a pre-specified decision rule: the smallest rank at which average median correlation across the two primary outcomes reached within 2% of its maximum across all regularised solutions (λ > 0), with the most heavily penalised lambda still meeting that threshold preferred at the chosen rank. This favoured regularisation without sacrificing meaningful predictive accuracy. The selected hyperparameters were rank = 45 and λ = 3.19, yielding an average median correlation of 0.97 against the two target outcomes compared to a maximum of 0.99 across the full grid (Supplementary Fig. 4). These median correlations reflect accuracy under residual leakage from subtests and are not interpretable as absolute performance estimates.

To evaluate imputation accuracy without leakage, a person-level holdout procedure was conducted where constituent subtests of ELOM total and WPPSI-IV_FSIQ_ were set to missing globally. For each measure, 100 repetitions were run, each masking a random 10% of individuals. SoftImpute^64^ was refitted at the fixed hyperparameters and imputed values at holdout positions were compared to observed values. The mean of the correlations between imputed and observed values were 0.57 (SD = 0.08) and 0.64 (SD = 0.09) for ELOM total and WPPSI-IV_FSIQ_ scores, respectively. This imputation accuracy was comparable to that of Malawsky et al.^7^ who also imputed WPPSI using other cognitive instruments and covariates in a British birth cohort.

For the final imputation, the model was fitted on the full unmasked matrix at the chosen hyperparameters. Observed outcome values were restored exactly post-imputation, and all outcomes were back-transformed to original units using per-column means and standard deviations from the observed data.

### Other exposures impacting development and cognitive performance

Maternal psychosocial factors were assessed across pre- and postnatal study visits and have been described in detail previously^65^. Socioeconomic status was estimated at the time of pregnancy using four measures. First, household income (per month) was self-reported as one of three categories: less than 1,000 ZAR, between 1,000 and 5,000 ZAR, and greater than 5,000 ZAR (approximately >60, 60-300, and <300 USD, respectively). Second, total asset count was self-reported as a continuous count of access to 13 indicators (electricity, running water, domestic servant, indoor flushing toilet, built-in kitchen sink, electric stove, cell phone, a motor car/truck, a motorcycle/moped, a bicycle, able to shop at supermarkets, access to financial services (such as a bank account), and have an account at a retail store). Third, parental employment was self-reported as “yes” if either parent had any work, even if not formal employment, as is often the case in these circumstances. Last, self-reported maternal EA: primary (typically ages 7-13), some secondary (typically ages 14-18), completed secondary, or any tertiary (typically ages 19+) education. Household income and maternal EA were treated as equally spaced ordinal variables, as associations with both outcomes displayed an approximately linear association with each successive category (Supplementary Fig. 5).

Prenatal substance exposure was derived from multiple sources and timepoints to improve reliability, given the tendency toward underreporting due to social stigma surrounding substance use during pregnancy. Prenatal maternal tobacco smoking was classified as positive if any of the following criteria were met: the Alcohol, Smoking and Substance Involvement Screening Test (ASSIST)^66^ item assessing tobacco use in the past three months, administered during pregnancy, indicated any use; the Fagerström nicotine dependence^67^ item “do you currently smoke tobacco,” also administered during pregnancy, indicated any use; or retrospective questionnaires at 3-6 weeks and 2 years postpartum indicated any tobacco use during pregnancy. Prenatal alcohol exposure was classified as positive if ASSIST scores were ≥11 (categorised as at least moderate risk) during pregnancy, or if retrospective questionnaires at 3-6 weeks and 2 years postpartum indicated consumption of ≥2 times per week or ≥4 drinks per week during pregnancy. Both exposures were coded as binary variables (yes/no).

### Blended genome exome data preparation

#### Library preparation

Genomic DNA (500 ng) was diluted to 120 µL in TE buffer (Invitrogen) and dispensed into a Covaris 96 microTUBE AFA Fiber Plate (Thin Foil; PN 520230). Samples were sheared to an approximate fragment size of 450 base pairs (bp) on a Covaris LE220Rsc focused-ultrasonicator (duration, 100 s; peak incident power, 450 W; duty factor, 15%; cycles per burst, 200; average incident power, 67.5 W). The sheared DNA was transferred from the plate and size-selected with 0.76× SPRIselect beads (Beckman Coulter) following the manufacturer’s standard procedure. End repair, A-tailing and adapter ligation were performed with the NEBNext Ultra II DNA Library Prep Kit (New England Biolabs) and IDT for Illumina TruSeq DNA UD Indexes (Illumina; unique dual-indexed, PCR-free adapters). After SPRI bead purification and elution in 40 µL elution buffer, a 10 µL aliquot was removed for PCR amplification and the remaining library was retained as the PCR-free library.

PCR was performed in a 50 µL reaction with KAPA HiFi HotStart ReadyMix (Roche) and P5 and P7 primers (10 µM; HPLC-purified; IDT). The P5 sequence was 5′-AATGATACGGCGACCACCGA-3′ and the P7 sequence was 5′-CAAGCAGAAGACGGCATACGA-3′. Cycling conditions were: initial denaturation at 98 °C for 5 min; 7 cycles of 98 °C for 30 s, 65 °C for 30 s and 72 °C for 2 min; final extension at 72 °C for 5 min; and a hold at 4 °C. Amplified libraries were purified with 0.6× SPRI beads and eluted in 40 µL elution buffer. Library concentrations were determined with the AccuClear fluorescent DNA quantification kit (Biotium).

#### Exome capture

Sixteen amplified libraries were pooled, and 500 ng of the pool was used for target enrichment by hybridisation capture. The capture used a custom Twist Bioscience exome probe set (Core Exome plus Broad Panel; design ID NGSTECustom_0001418). Hybridisation capture, streptavidin bead-mediated recovery of probe-bound fragments and post-capture library enrichment followed the Twist target enrichment workflow, according to the manufacturer’s recommendations. Enriched libraries were purified and quantified with the AccuClear kit. Three capture pools of 16 libraries each were then combined to give a single 48-plex exome-capture pool.

#### Pooling, quantification and sequencing

The PCR-free libraries were quantified by qPCR with the KAPA Library Quantification Kit (Roche) and pooled equimolarly, with 48 libraries per pool. The 48-plex exome-capture pool and the 48-plex PCR-free pool were each quantified by qPCR with the same kit. For the molarity calculations, an assumed fragment size of 777 bp was used for the PCR-free pool. For the exome-capture pool, the average fragment size was determined by Agilent TapeStation D5000 analysis (region analysis). The two pools were combined at a ratio of 37:63 (exome-capture:PCR-free) and sequenced on one lane of an Illumina NovaSeq X 25B flow cell, 150 PE. See Supplementary Fig. 6 for a full overview of the BGE sequencing pipeline used here.

#### Variant calling

Germline variant calling was performed using GATK v4.6.0.0 HaplotypeCaller^68^ on the hs38DH (GRCh38) reference genome, with joint genotyping conducted across all 2,254 samples within a modified Sarek pipeline^69,70^.

#### Sample quality control

Sample contamination was assessed using VerifyBamID v2.0.1^71^, and samples with freemix scores >0.05 were excluded. Duplicate samples were identified using supplier identifiers, with lower-coverage duplicates removed. Sample quality control was conducted using Hail v0.2 following the WxS-QC pipeline recommendations^72^. Genetic sex was imputed using inbreeding coefficient thresholds (F >0.8 for males, F <0.4 for females) and compared against reported sex to identify discordant samples. Sample-level quality control metrics including SNV count, transition/transversion ratio, heterozygosity rate, heterozygote/homozygote ratio, counts of transitions, transversions, insertions, deletions, and insertion/deletion ratio were computed. To account for population structure, linear regression models were fitted for each metric using the first 10 principal components (PCs) as covariates, and samples with residuals outside median ±3.5 MAD were excluded.

PCs were calculated using unrelated samples with related samples projected into the PC space derived from the unrelated samples. Of 2,254 samples initially processed, 116 were excluded across all quality control stages, leaving 2,138 samples (94.9%) for downstream analyses.

#### Variant quality control and annotation

Quality control was conducted using Hail v0.2 following the WxS-QC pipeline recommendations^72^. Analyses were restricted to variants located in exonic regions targeted by Twist Human Core Exome intervals ±300 bp. A random forest classifier was trained on a high-confidence truth set compiled from GATK resource bundle datasets, including 1000 Genomes Omni 2.5 genotyping array sites, HapMap 3.3 reference panel, 1000 Genomes Phase 1 high-confidence SNPs, Mills and 1000 Genomes gold-standard indels, with putative false positives defined by hard filters on Quality by Depth, Fisher Strand, and Mapping Quality metrics. Variants were ranked by random forest score and grouped into 100 bins, separately for SNVs and indels. Bin distributions of truth set variants and other quality metrics were used to choose candidate random forest bin thresholds. Final filtering thresholds were chosen by jointly evaluating variant level and genotype level filters. For each combination of random forest bin threshold, genotype depth (DP), genotype quality (GQ), heterozygous allele balance (AB) and minimum post-filter call rate (the fraction of samples whose genotype at the site passed the DP, GQ and AB thresholds), we calculated the proportions of truth set true positive and putative false positive variants retained. Genotype-level filtering was applied using medium-stringency thresholds: for SNVs, genotypes were retained if bin <= 92, DP ≥5, GQ ≥15, AB ≥0.2, and call rate ≥0.5; for indels, genotypes were retained if bin <= 68, DP ≥10, GQ ≥20, AB ≥0.2, and call rate ≥0. These thresholds retained 99.47% and 95.37% of true positive SNVs and indels, respectively, and 0.19% and 0.45% of false positive SNVs and indels, respectively. Genotypes and variants failing these criteria were excluded. Genotypes failing these criteria were set to missing. Passing variants were annotated using Ensembl Variant Effect Predictor (VEP) v113.4^73^ with LOFTEE^74^ and combined annotation dependent depletion (CADD)^75^ plugins.

#### Analytic sample preparation

Preparatory analyses were restricted to biallelic variants with MAF > 0.05 and missingness < 0.01 using PLINK2^76,77^. Relatedness was estimated among mothers using KING^78^, and mothers with a kinship coefficient > 0.0884 were pruned, retaining the largest set of unrelated mothers. Hardy-Weinberg equilibrium testing was performed on this unrelated mother set, excluding variants with *P* < 1×10^−10^. Variants within known long-range LD regions (GRCh38) were excluded^79^, and the remaining variants were LD-pruned using PLINK2 with a window of 200 variants, a step size of 50 variants and an r^2^ threshold of 0.2. Principal component analysis was then conducted on the remaining variants to define a reference PC space, and all children were projected into this space using the saved eigenvectors, yielding 20 PC coordinates per child. As a further quality control measure, relatedness between mothers and their assigned children was confirmed using KING^78^, and only mother-child pairs with a kinship coefficient consistent with first-degree relatives were retained. Among children, those with a kinship coefficient ≥ 0.0625 to any other child were identified as related, and a single representative per related cluster was retained based on lowest genotype missingness. Following all quality control steps, 843 mother-child dyads were retained and used in downstream analyses (Supplementary Fig. 7).

### Rare variant burden

#### Classification of deleterious rare variants

Rare variants were extracted from unrelated children and their mothers per autosome using VCFtools^80^ and bcftools^81^. Variants were filtered to minor allele count of one (singletons) in the children and mothers separately and additionally required to have an allele frequency below 1×10⁻⁵ in gnomAD v4.1^82^ joint allele frequency across all population groups. Rare variants were classified using bcftools with VEP consequence annotations^73^. All variants were annotated using the MANE Select transcript per variant^83^.

pLoF variants were required to be classified as high-confidence LoF by LOFTEE^74^ and have CADD score >25^75^. Variants falling in the terminal exon or terminal intron were excluded, as these are less likely to trigger nonsense-mediated decay and may not result in true loss of function. Synonymous variants were defined as those annotated as synonymous_variant, with no additional functional filtering applied.

#### Calculating rare variant burden scores

Following the method of Malawsky et al.^7^, we calculated autosomal RVB using the following formula:

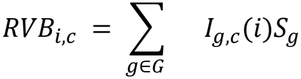

where *I_g_*_,*c*_(*i*) is an indicator function denoting whether individual *i* carries at least one variant of consequence class *c* in gene *g*, *S_g_* is the estimated fitness cost for heterozygous carriers of a pLoF allele in gene *g* as reported by Sun et al.^84^, and *G* denotes the set of all autosomal genes. Put simply, the RVB here aggregates gene-specific selection coefficients (a measure of evolutionary constraint) across all exonic genes in which an individual carries rare predicted loss-of-function (RVB_pLoF_). A parallel score derived from rare synonymous variants (RVB_synonymous_) served as a negative control.

### Associations between genetic measures and child development and cognitive performance

Cross-sectional association analyses were conducted via linear regression using the *lm* function in R, restricting to unrelated children as follows:

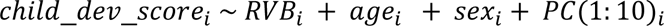

where child_dev_score_i_ is either ELOM total score or WPPSI-IV_FSIQ_ score, RVB _i_ is the rare variant burden score for child *i*, age_i_ is their age in months and PC1:10 represents their first ten genetic PCs.

### Minimally and fully adjusted associations between genetic and other factors and child development and cognitive performance

To assess the contributions of RVB and other factors to child developmental and cognitive outcomes, we fitted a series of minimally and fully adjusted linear regression models in the analytic sample of unrelated children. All models included age at assessment (months), sex, and the first ten child genetic PCs as covariates.

Minimally adjusted models tested each predictor individually, adjusting only for the covariates above. Fully adjusted models included all predictors simultaneously in a single model, serving as a robustness check on the minimally adjusted estimates and allowing assessment of each predictor’s independent contribution after accounting for all others. To quantify the variance in child developmental and cognitive outcomes explained by each predictor, we calculated the square of its standardised effect size from the minimally adjusted model which represents the direct variance contribution of the predictor holding other covariates constant (i.e., excluding covariance terms with other predictors in the model). There were two primary analyses in the current study: the associations between child RVB_pLoF_ and the developmental and cognitive outcomes (ELOM total and WPPSI-IV_FSIQ_, respectively). Therefore, a Bonferroni correction was applied across these two tests, giving a corrected significance threshold of *P* < 0.05/2. Additionally, a Bonferroni correction was applied across the minimally adjusted models for all exposure variables (*n* = 8) across both developmental outcomes, leading to a corrected significance threshold of *P* < 0.05/16.

## Acknowledgements

We thank the mothers and their children for participating in the study and the study staff, the clinical and administrative staff of the Western Cape Government Health Department at Paarl Hospital and at the clinics for support of the study. We thank the Human Genetic Informatics group at the Wellcome Sanger Institute for assisting in the generation and preparation of the blended genome-exome sequencing data. We would like to acknowledge the late Professor Dan J. Stein for his invaluable contributions to psychiatry, neuroscience, and mental health research. His intellectual generosity, mentorship, and unwavering support shaped this work and the broader field in lasting ways. His scientific legacy and his kindness to colleagues continue to inspire us. M.A.O. was supported by the Centre for Brain-Behaviour (University of Cape Town), the Ernest and Ethel Eriksen Trust, and the South African Medical Research Council (SAMRC) through its Division of Research Capacity Development under the SAMRC Postgraduate Research Associate Programme with funding received from the National Department of Health. The Drakenstein Child Health Study was funded by the Gates Foundation (OPP1017641, OPP1017579) and the Wellcome Trust (221372/Z/20/Z). Additional support for HJZ, DJS and KAD was provided by the South African Medical Research Council and the National Research Foundation. This research was funded in part by Wellcome (grant no. 220540/Z/20/A, ‘Wellcome Sanger Institute Quinquennial Review 2021–2026’). For the purpose of open access, the authors have applied a CC-BY public copyright license to any author-accepted manuscript version arising from this submission. Funders had no role in the conceptualization, design, data collection, analysis, decision to publish, or preparation of the manuscript.

## Author contributions

M.A.O. conducted all analyses under the supervision of D.S.M., with input from O.W. and M.S.M. H.C.M. provided overall supervision and directed the study. R.Y.E., M.M., V.O., D.P. and S.W. performed the generation and preparation of the blended genome exome data for the DCHS. H.J.Z. conceptualised the Drakenstein Child Health Study; D.J.S. led its biopsychosocial arm and K.A.D. led its child neurodevelopmental arm. M.A.O., D.S.M and H.C.M. provided key intellectual input. M.A.O. wrote the manuscript with input from D.S.M. and H.C.M. All living authors read and approved the final manuscript.

## Data availability

The Drakenstein Child Health Study is committed to the principle of data sharing. De-identified data will be made available to requesting researchers as appropriate. Requests for collaborations are welcome. More information can be found on our website [http://www.paediatrics.uct.ac.za/scah/dclhs].

## References

1 Johnson, W., Corley, J., Starr, J. M. & Deary, I. J. Psychological and physical health at age 70 in the Lothian Birth Cohort 1936: Links with early life IQ, SES, and current cognitive function and neighborhood environment. Health Psychology 30, 1–11 (2011). 10.1037/a0021834

2 Strenze, T. Intelligence and socioeconomic success: A meta-analytic review of longitudinal research. Intelligence 35, 401–426 (2007). 10.1016/j.intell.2006.09.004

3 Christensen, G. T., Mortensen, E. L., Christensen, K. & Osler, M. Intelligence in young adulthood and cause-specific mortality in the Danish Conscription Database – A cohort study of 728,160 men. Intelligence 59, 64–71 (2016). 10.1016/j.intell.2016.08.001

4 Martin, L. T., Fitzmaurice, G. M., Kindlon, D. J. & Buka, S. L. Cognitive performance in childhood and early adult illness: a prospective cohort study. Journal of Epidemiology and Community Health 58, 674–679 (2004). 10.1136/jech.2003.016444

5 Trzaskowski, M., Yang, J., Visscher, P. M. & Plomin, R. DNA evidence for strong genetic stability and increasing heritability of intelligence from age 7 to 12. Molecular Psychiatry 19, 380–384 (2014). 10.1038/mp.2012.191

6 Weiner, D. J. et al. Polygenic architecture of rare coding variation across 394,783 exomes. Nature 614, 492–499 (2023). 10.1038/s41586-022-05684-z

7 Malawsky, D. S. et al. Common and rare genetic variant associations with cognitive performance across development in British birth cohorts. Nature Human Behaviour (2026). 10.1038/s41562-026-02491-8

8 Davis, O. S. P., Arden, R. & Plomin, R. g in middle childhood: Moderate genetic and shared environmental influence using diverse measures of general cognitive ability at 7, 9 and 10 years in a large population sample of twins. Intelligence 36, 68–80 (2008). 10.1016/j.intell.2007.01.006

9 Study, D. D. D. Prevalence and architecture of de novo mutations in developmental disorders. Nature 542, 433–438 (2017). 10.1038/nature21062

10 Chu, J. T. W. et al. Impact of prenatal alcohol exposure on neurodevelopmental outcomes: a systematic review. Health Psychology and Behavioral Medicine 10, 973–1002 (2022). 10.1080/21642850.2022.2129653

11 Puga, T. B., Dai, H. D., Wang, Y. & Theye, E. Maternal tobacco use during pregnancy and child neurocognitive development. JAMA Network Open 7, e2355952 (2024). 10.1001/jamanetworkopen.2023.55952

12 Du, J. et al. Association between parental age, brain structure, and behavioral and cognitive problems in children. Molecular Psychiatry 27, 967–975 (2022). 10.1038/s41380-021-01325-5

13 Nivins, S., Padilla, N., Kvanta, H. & Ådén, U. Gestational Age and Cognitive Development in Childhood. JAMA Network Open 8, e254580 (2025). 10.1001/jamanetworkopen.2025.4580

14 Morales, S. et al. Maternal education prospectively predicts child neurocognitive function: An environmental influences on child health outcomes study. Developmental Psychology 60, 1028–1040 (2024). 10.1037/dev0001642

15 Rakesh, D., Lee, P. A., Gaikwad, A. & McLaughlin, K. A. Annual Research Review: Associations of socioeconomic status with cognitive function, language ability, and academic achievement in youth: a systematic review of mechanisms and protective factors. Journal of Child Psychology and Psychiatry 66, 417–439 (2025). 10.1111/jcpp.14082

16 Xiao, Y. et al. Patterns of social determinants of health and child mental health, cognition, and physical health. JAMA Pediatrics 177, 1294 (2023). 10.1001/jamapediatrics.2023.4218

17 Hart, S. A., Little, C. & Van Bergen, E. Nurture might be nature: cautionary tales and proposed solutions. npj Science of Learning 6 (2021). 10.1038/s41539-020-00079-z

18 Kuchenbaecker, K. & Navoly, G. Ancestral diversity in complex disease genetics: from discovery to translation. Nature Reviews Genetics 27, 405–419 (2026). 10.1038/s41576-025-00921-3

19 De Lillo, A. et al. Cross-ancestry genome-wide association studies identified heterogeneous loci associated with differences of allele frequency and regulome tagging between participants of European descent and other ancestry groups from the UK Biobank. Human Molecular Genetics 30, 1457–1467 (2021). 10.1093/hmg/ddab114

20 Virolainen, S. J., Vonhandorf, A., Viel, K. C. M. F., Weirauch, M. T. & Kottyan, L. C. Gene–environment interactions and their impact on human health. Genes & Immunity 24, 1–11 (2022). 10.1038/s41435-022-00192-6

21 Donald, K. A. et al. Drakenstein Child Health Study (DCHS): investigating determinants of early child development and cognition. BMJ Paediatrics Open 2, e000282 (2018). 10.1136/bmjpo-2018-000282

22 Lankheet, I. et al. Wide-scale geographical analysis of genetic ancestry in the South African Coloured population. BMC Biol 23, 219 (2025). 10.1186/s12915-025-02317-5

23 de Wit, E. et al. Genome-wide analysis of the structure of the South African Coloured Population in the Western Cape. Human Genetics 128, 145–153 (2010). 10.1007/s00439-010-0836-1

24 Quintana-Murci, L. et al. Strong maternal Khoisan contribution to the South African Coloured population: A case of gender-biased admixture. The American Journal of Human Genetics 86, 611–620 (2010). 10.1016/j.ajhg.2010.02.014

25 Wechsler, D. WPPSI-IV: Wechsler Preschool & Primary Scale of Intelligence: Manual. (Pearson Education, 2012).

26 Snelling, M., Dawes, A., Biersteker, L., Girdwood, E. & Tredoux, C. The development of a South African Early Learning Outcomes Measure: A South African instrument for measuring early learning program outcomes. Child: Care, Health and Development 45, 257–270 (2019). 10.1111/cch.12641

27 van den Berg, D. M., et al. Imputation of fluid intelligence scores reduces ascertainment bias and increases power for analyses of common and rare variants. medRxiv, 2025.2006.2018.25329418 (2025). 10.1101/2025.06.18.25329418

28 Piotrowski, C. Neuropsychological testing in professional psychology specialties: Summary findings of 36 Studies (1990-2016) in applied settings. Journal of the Indian Academy of Applied Psychology 43, 134–144 (2017).

29 Williams, M. E. et al. Neurodevelopmental assessments used to measure preschoolers’ cognitive development in Latin America: a systematic review. Journal of Pediatric Psychology 49, 321–339 (2024). 10.1093/jpepsy/jsad089

30 Mattson, S. N., Crocker, N. & Nguyen, T. T. Fetal Alcohol Spectrum Disorders: Neuropsychological and behavioral features. Neuropsychology Review 21, 81–101 (2011). 10.1007/s11065-011-9167-9

31 Bandoli, G., Hayes, S. & Delker, E. Low to moderate prenatal alcohol exposure and neurodevelopmental outcomes: A narrative review and methodological considerations. Alcohol Research: Current Reviews 43, 01 (2023). 10.35946/arcr.v43.1.01

32 Hindy, G. et al. Rare coding variants in 35 genes associate with circulating lipid levels—A multi-ancestry analysis of 170,000 exomes. The American Journal of Human Genetics 109, 81–96 (2022). 10.1016/j.ajhg.2021.11.021

33 Jurgens, S. J. et al. Rare coding variant analysis for human diseases across biobanks and ancestries. Nature Genetics 56, 1811–1820 (2024). 10.1038/s41588-024-01894-5

34 Liu, D. et al. Schizophrenia risk conferred by rare protein-truncating variants is conserved across diverse human populations. Nature Genetics 55, 369–376 (2023). 10.1038/s41588-023-01305-1

35 Palmer, D. S. et al. The Biobank Rare Variant consortium powers the discovery of rare genetic associations through global collaboration. medRxiv (2026). 10.64898/2026.05.21.26353759

36 Hou, K. et al. Causal effects on complex traits are similar for common variants across segments of different continental ancestries within admixed individuals. Nature Genetics 55, 549–558 (2023). 10.1038/s41588-023-01338-6

37 Odd, D., Evans, D. & Emond, A. Preterm birth, age at school entry and educational performance. PLOS ONE 8, e76615 (2013). 10.1371/journal.pone.0076615

38 Donald, K. A. et al. Risk and protective factors for child development: An observational South African birth cohort. PLoS Med 16, e1002920 (2019). 10.1371/journal.pmed.1002920

39 Evans, J., Heron, J., Patel, R. R. & Wiles, N. Depressive symptoms during pregnancy and low birth weight at term. British Journal of Psychiatry 191, 84–85 (2007). 10.1192/bjp.bp.105.016568

40 Barnett, W. et al. Maltreatment in childhood and intimate partner violence: A latent class growth analysis in a South African pregnancy cohort. Child Abuse & Neglect 86, 336–348 (2018). 10.1016/j.chiabu.2018.08.020

41 Bowen, E., Heron, J., Waylen, A. & Wolke, D. Domestic violence risk during and after pregnancy: findings from a British longitudinal study. BJOG: An International Journal of Obstetrics and Gynaecology 112, 1083–1089 (2005). 10.1111/j.1471-0528.2005.00653.x

42 Scarr-Salapatek, S. Race, social class, and IQ. Science 174, 1285–1295 (1971). doi:10.1126/science.174.4016.1285

43 Tucker-Drob, E. M. & Bates, T. C. Large cross-national differences in gene × socioeconomic status interaction on intelligence. Psychological Science 27, 138–149 (2016). 10.1177/0956797615612727

44 Turkheimer, E., Haley, A., Waldron, M., D’Onofrio, B. & Gottesman, I. I. Socioeconomic status modifies heritability of IQ in young children. Psychological Science 14, 623–628 (2003). 10.1046/j.0956-7976.2003.psci_1475.x

45 Yengo, L. et al. Within-family heritability estimates for behavioural and disease phenotypes from 500,000 sibling pairs of diverse ancestries. medRxiv, 2025.2009.2017.25336022 (2025). 10.1101/2025.09.17.25336022

46 Klein, M. & Kühhirt, M. Parental education and children’s cognitive development: a prospective approach. Social Forces 104, 1587–1606 (2026). 10.1093/sf/soaf146

47 Slemming, W., Cele, R. & Richter, L. M. Quality of early childcare in the home and cognitive development at age 5: results from the South African birth to Twenty Plus cohort study. Early Child Development and Care 192, 1284–1297 (2022). 10.1080/03004430.2020.1868449

48 Lövdén, M., Fratiglioni, L., Glymour, M. M., Lindenberger, U. & Tucker-Drob, E. M. Education and Cognitive Functioning Across the Life Span. Psychological Science in the Public Interest 21, 6–41 (2020). 10.1177/1529100620920576

49 Hill, W. D. et al. A combined analysis of genetically correlated traits identifies 187 loci and a role for neurogenesis and myelination in intelligence. Molecular Psychiatry 24, 169–181 (2019). 10.1038/s41380-017-0001-5

50 Lee, J. J. et al. Gene discovery and polygenic prediction from a genome-wide association study of educational attainment in 1.1 million individuals. Nature Genetics 50, 1112–1121 (2018). 10.1038/s41588-018-0147-3

51 Savage, J. E. et al. Genome-wide association meta-analysis in 269,867 individuals identifies new genetic and functional links to intelligence. Nature Genetics 50, 912–919 (2018). 10.1038/s41588-018-0152-6

52 Sniekers, S. et al. Genome-wide association meta-analysis of 78,308 individuals identifies new loci and genes influencing human intelligence. Nature Genetics 49, 1107–1112 (2017). 10.1038/ng.3869

53 Trampush, J. W. et al. GWAS meta-analysis reveals novel loci and genetic correlates for general cognitive function: a report from the COGENT consortium. Molecular Psychiatry 22, 336–345 (2017). 10.1038/mp.2016.244

54 Wertz, J. et al. Using DNA from mothers and children to study parental investment in children’s educational attainment. Child Development 91, 1745–1761 (2020). 10.1111/cdev.13329

55 Ruan-Iu, L. et al. Assessing early childhood fluid reasoning in low- and middle-income nations: validity of the Wechsler Preschool and Primary Scale of Intelligence across seven MAL-ED sites. Journal of Psychoeducational Assessment 38, 256–262 (2020). 10.1177/0734282919850040

56 Tofail, F. et al. Effects of early water, sanitation, handwashing, and nutrition interventions on child development at school age: a follow-on study of a cluster-randomized trial in rural Bangladesh. PLOS Medicine 22, e1004793 (2025). 10.1371/journal.pmed.1004793

57 Shrestha, M. et al. The relationship between the ages and stages questionnaire, 3rd edition scores in early childhood and future cognitive abilities in young Nepalese children. BMC Pediatr 24, 642 (2024). 10.1186/s12887-024-05112-3

58 Zar, H. J., Barnett, W., Myer, L., Stein, D. J. & Nicol, M. P. Investigating the early-life determinants of illness in Africa: the Drakenstein Child Health Study. Thorax 70, 592–594 (2015). 10.1136/thoraxjnl-2014-206242

59 Koopowitz, S.-M., Hoffman, N., Zar, H. J. & Stein, D. J. Key biopsychosocial lessons from a South African birth cohort: A review and reflection. 2025 31 (2025). 10.4102/sajpsychiatry.v31i0.2478

60 Smit, J., van den Berg, C. E., Bekker, L. G., Seedat, S. & Stein, D. J. Translation and cross-cultural adaptation of a mental health battery in an African setting. African Health Sciences 6, 215–222 (2006). 10.5555/afhs.2006.6.4.215

61 Harris, P. A. et al. The REDCap consortium: Building an international community of software platform partners. Journal of Biomedical Informatics 95, 103208 (2019). 10.1016/j.jbi.2019.103208

62 Harris, P. A. et al. Research electronic data capture (REDCap)—A metadata-driven methodology and workflow process for providing translational research informatics support. Journal of Biomedical Informatics 42, 377–381 (2009). 10.1016/j.jbi.2008.08.010

63 Syeda, M. M. & Climie, E. A. Test Review: Wechsler Preschool and Primary Scale of Intelligence–Fourth Edition. Journal of Psychoeducational Assessment 32, 265–272 (2014). 10.1177/0734282913508620

64 Hastie, T., Mazumder, R., Lee, J. & Zadeh, R. Matrix completion and low-rank SVD via fast alternating least squares. Journal of Machine Learning Research 16, 3367–3402 (2015).

65 Stein, D. J. et al. Investigating the psychosocial determinants of child health in Africa: The Drakenstein Child Health Study. Journal of Neuroscience Methods 252, 27–35 (2015). 10.1016/j.jneumeth.2015.03.016

66 Group, W. A. W. The alcohol, smoking and substance involvement screening test (ASSIST): development, reliability and feasibility. Addiction 97, 1183–1194 (2002).

67 Heatherton, T. F., Kozlowski, L. T., Frecker, R. C. & Fagerstrom, K. O. The Fagerström test for nicotine dependence: a revision of the Fagerstrom Tolerance Questionnaire. British journal of addiction 86, 1119–1127 (1991).

68 van der Auwera, G. & O’Connor, B. D. Genomics in the Cloud: Using Docker, GATK, and WDL in Terra. (O’Reilly Media, Incorporated, 2020).

69 Hanssen, F. et al. Scalable and efficient DNA sequencing analysis on different compute infrastructures aiding variant discovery. NAR Genom Bioinform 6, lqae031 (2024). 10.1093/nargab/lqae031

70 Garcia, M. et al. Sarek: A portable workflow for whole-genome sequencing analysis of germline and somatic variants. F1000Res 9, 63 (2020). 10.12688/f1000research.16665.2

71 Zhang, F. et al. Ancestry-agnostic estimation of DNA sample contamination from sequence reads. Genome Research 30, 185–194 (2020). 10.1101/gr.246934.118

72 Zakharov, G. et al. WxS-QC - a quality control pipeline for human germline short-variant Whole-Genome and Whole-Exome cohorts for population-scale analyses. Bioinformatics (2026). 10.1093/bioinformatics/btag527

73 McLaren, W. et al. The Ensembl Variant Effect Predictor. Genome Biology 17, 122 (2016). 10.1186/s13059-016-0974-4

74 Karczewski, K. J. et al. The mutational constraint spectrum quantified from variation in 141,456 humans. Nature 581, 434–443 (2020). 10.1038/s41586-020-2308-7

75 Kircher, M. et al. A general framework for estimating the relative pathogenicity of human genetic variants. Nature Genetics 46, 310–315 (2014). 10.1038/ng.2892

76 PLINK (2015).

77 Chang, C. C. et al. Second-generation PLINK: rising to the challenge of larger and richer datasets. GigaScience 4 (2015). 10.1186/s13742-015-0047-8

78 Manichaikul, A. et al. Robust relationship inference in genome-wide association studies. Bioinformatics 26, 2867–2873 (2010). 10.1093/bioinformatics/btq559

79 Price, A. L. et al. Long-range LD can confound genome scans in admixed populations. The American Journal of Human Genetics 83, 132–135 (2008). 10.1016/j.ajhg.2008.06.005

80 Danecek, P. et al. The variant call format and VCFtools. Bioinformatics 27, 2156–2158 (2011). 10.1093/bioinformatics/btr330

81 Danecek, P. et al. Twelve years of SAMtools and BCFtools. Gigascience 10 (2021). 10.1093/gigascience/giab008

82 Chen, S. et al. A genomic mutational constraint map using variation in 76,156 human genomes. Nature 625, 92–100 (2024). 10.1038/s41586-023-06045-0

83 Kersey, P. J. et al. Ensembl Genomes 2016: more genomes, more complexity. Nucleic Acids Research 44, D574–D580 (2016). 10.1093/nar/gkv1209

84 Sun, K. Y. et al. A deep catalogue of protein-coding variation in 983,578 individuals. Nature 631, 583–592 (2024). 10.1038/s41586-024-07556-0

85 quantreg: Quantile Regression (2025).

