## Supplementary Material for "Consistent associations between rare exonic variant burden and child development and cognition in African and European populations"

### Supplementary Figures

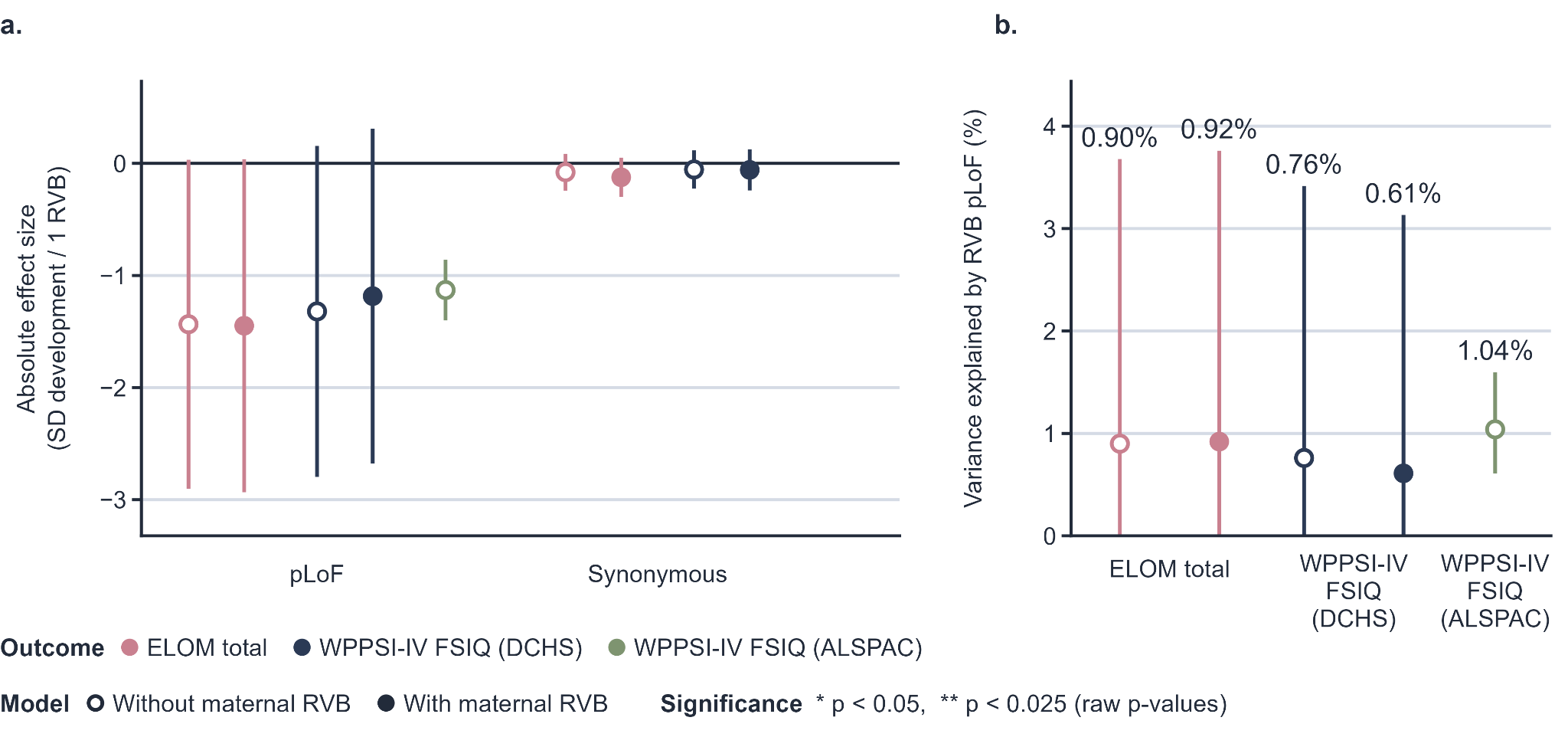

**Supplementary Fig. 1**: **Associations between rare variant burden (RVB) and child developmental and cognitive measures.** Absolute effect sizes and variance explained by RVB in observed ELOM total scores (*n* = 466 mother-child dyads) and WPPSI-IV_FSIQ_ performance (*n* = 460 mother-child dyads) from the current Drakenstein Child Health cohort and from Malawsky et al.^7^ (*n* = 1,595). **a**) Absolute effects of RVB stratified by variant class and **b**) variance explained by RVB_pLoF_. Open and filled symbols indicate models excluding and including maternal RVB_pLoF_, respectively. * *P* < 0.05, ** *P* < 0.05/2.

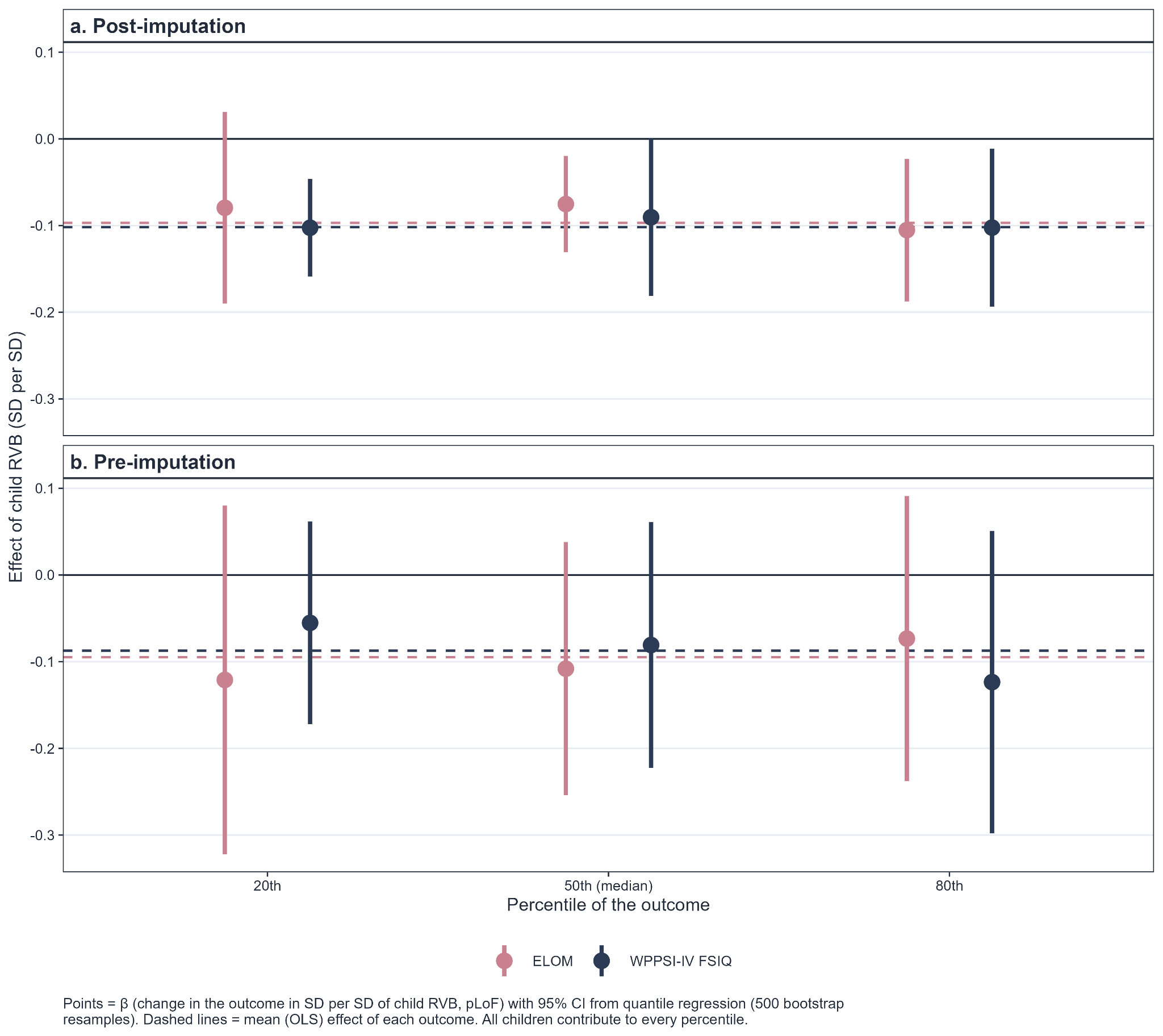

**Supplementary Fig. 2:** **Associations between rare variant burden and tails of developmental and cognitive outcome distributions.** Standardised effect sizes and 95% CIs for quantile regression of the 20th, 50th and 80th percentiles in linear regression models (development ~ standardised_RVB_pLoF_ + age + sex + PC1:10) with no correction for maternal RVB_pLoF_ or environmental exposures. In the post-imputation dataset, *n* = 843 for both outcomes, while for the pre-imputation datasets, *n* = 466 for ELOM total and *n* = 454 for WPPSI-IV_FSIQ_.

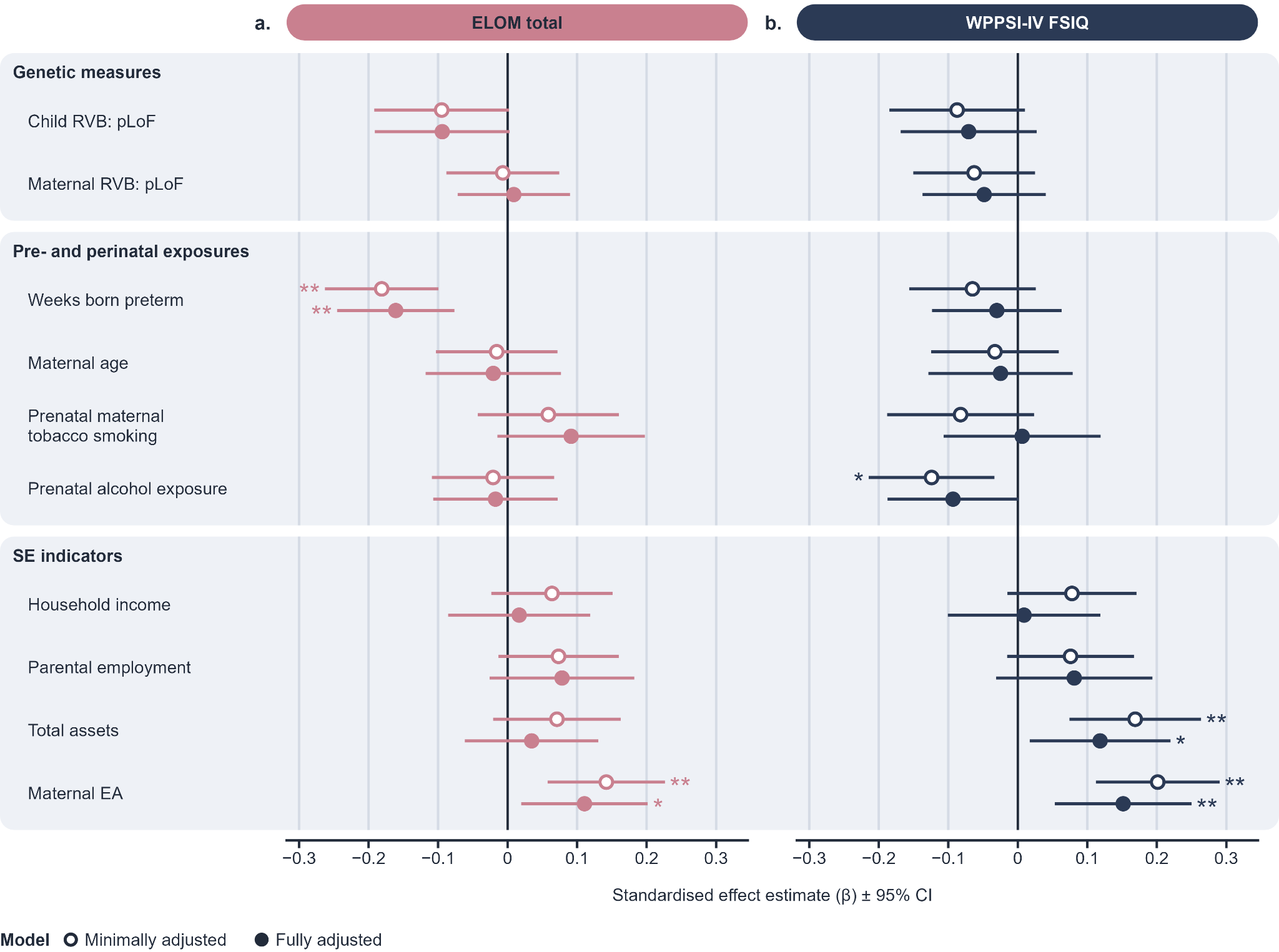

**Supplementary Fig. 3: Effects of genetic and environmental predictors from minimally and fully adjusted models on pre-imputed developmental and cognitive outcomes.** Standardised effects and 95% confidence intervals for associations with **a**) ELOM total scores (*n* = 466 for all minimally adjusted models except prenatal alcohol exposure where *n* = 454; *n* = 454 for fully adjusted model) and **b**) WPPSI-IV_FSIQ_ scores (*n* = 460 for all minimally adjusted models except prenatal alcohol exposure where *n* = 446; *n* = 446 for fully adjusted model) from mother-child dyads from the Drakenstein Child Health Study. Open and filled symbols indicate minimally and fully adjusted models, respectively. # *P* < 0.05. * *P* < 0.05/2. ** *P* < 0.05/16.

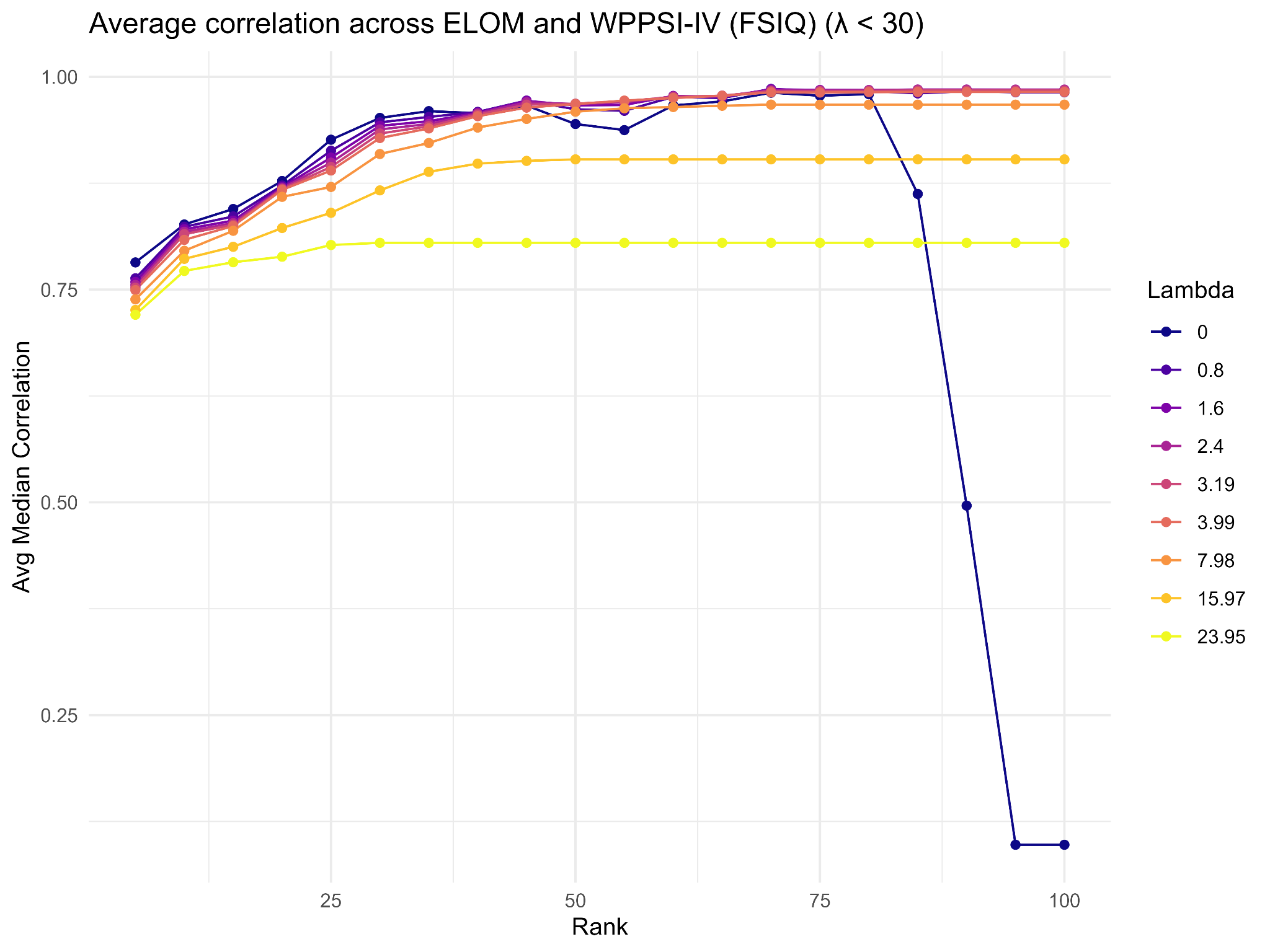

**Supplementary Fig. 4: Grid search results for SoftImpute rank and regularisation parameter (λ), averaged across ELOM total and WPPSI-IV_FSIQ_ scores.** For each combination of rank (5-100, in steps of 5) and λ (λ < 30), 10% of observed values per outcome were masked, imputed via matrix completion, and correlated with the true observed values; correlation was first summarised as a per-outcome median across masked cells, then averaged across the two target outcomes. Each line represents a distinct λ value, showing how average correlation varies with rank.

**a.**

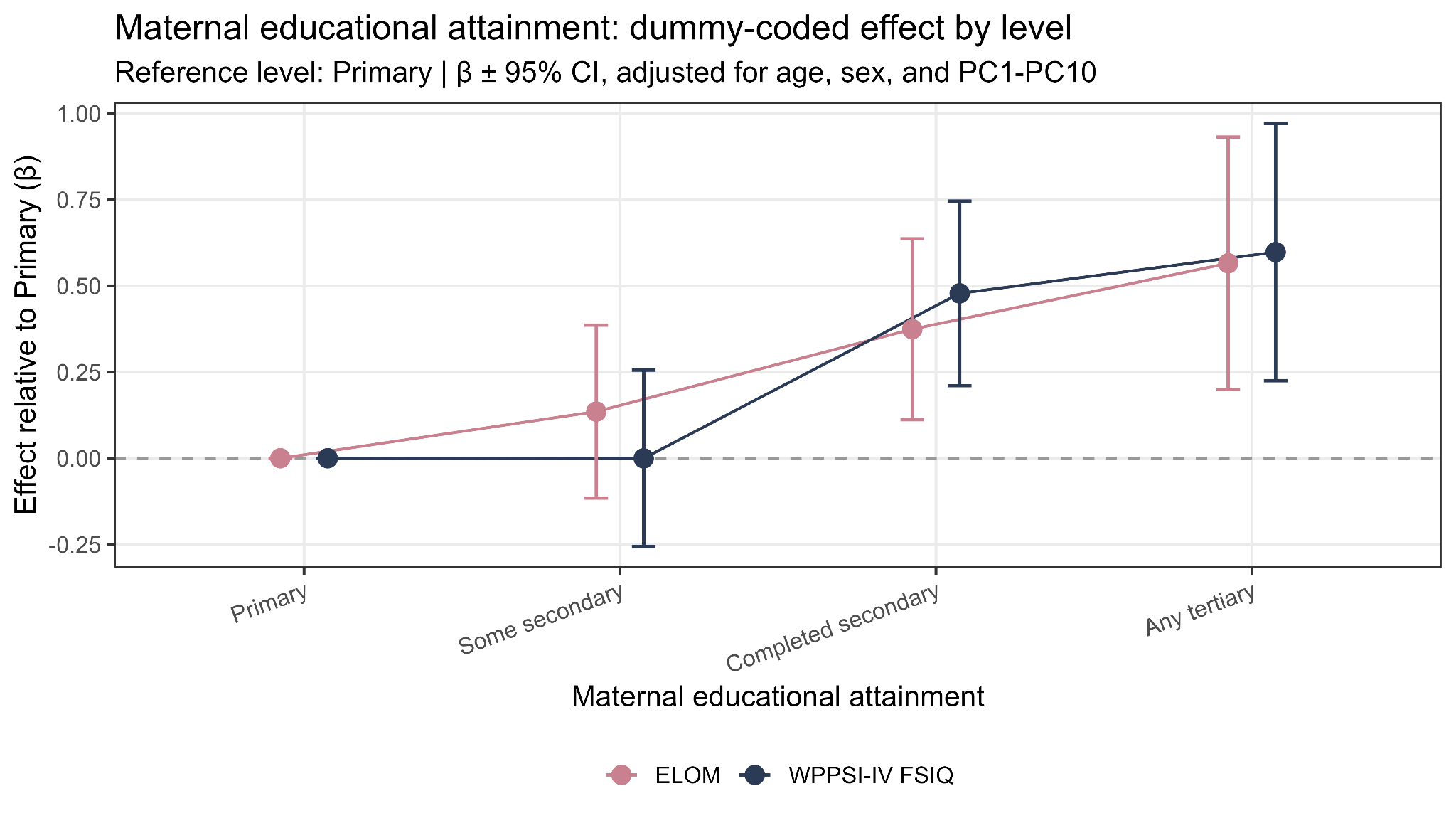

**b.**
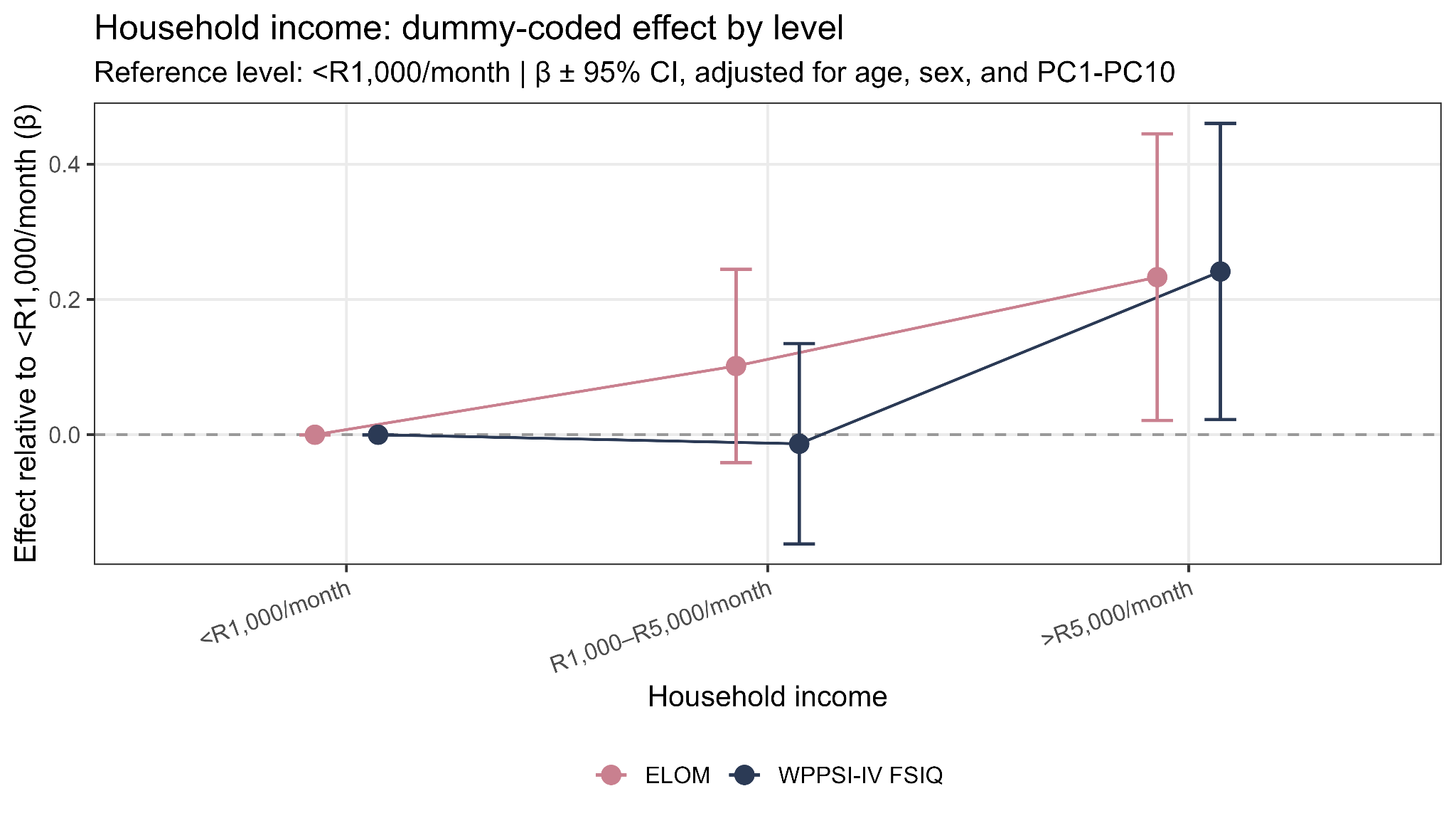

**Supplementary Fig. 5: Dummy-coded effects relative to references.** Models are adjusted for child age (months), sex and first ten child genetic principal components. **a)** Maternal educational attainment with primary school level as the reference. **b)** Household income with <1,000 ZAR as the reference.

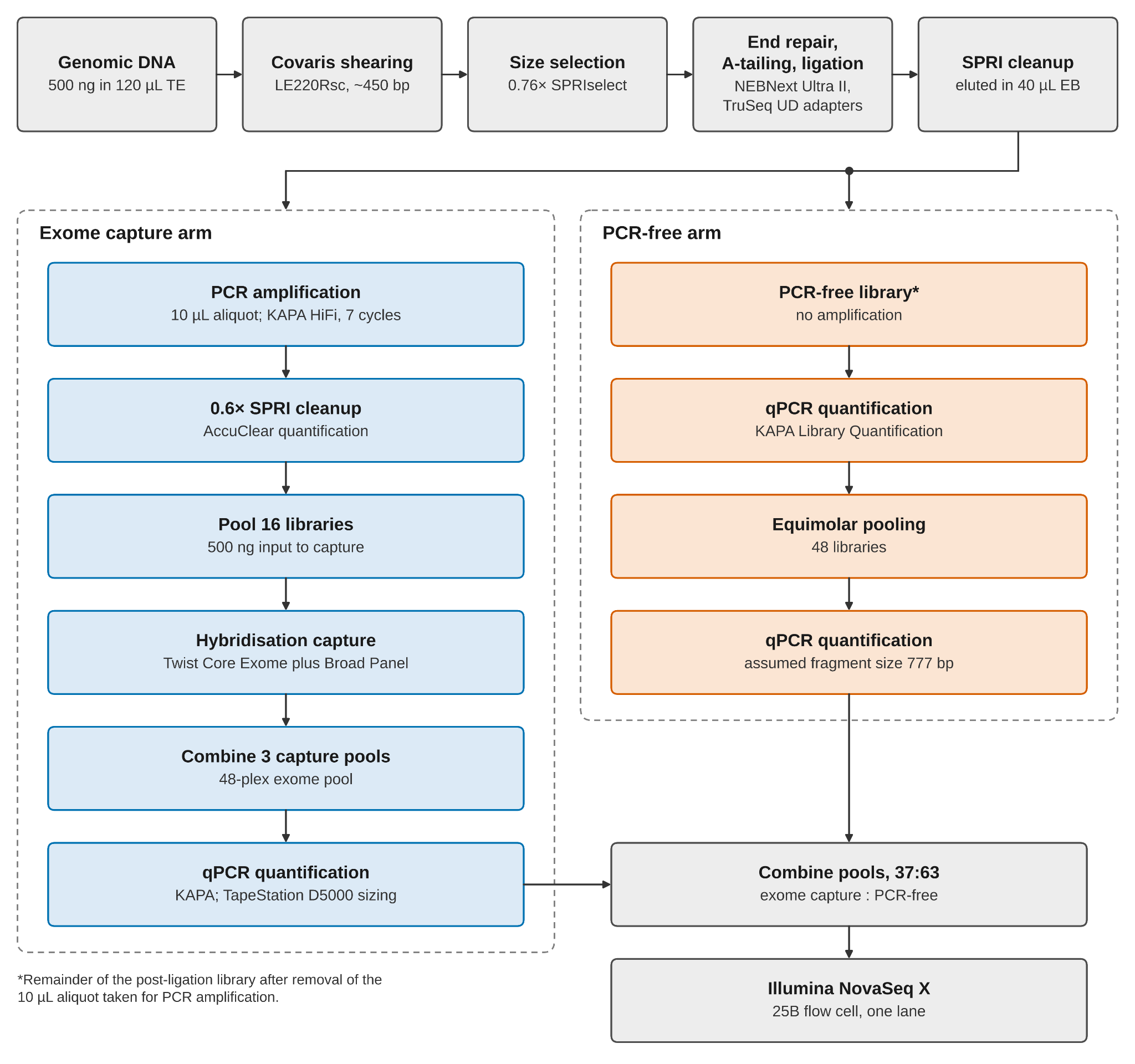

**Supplementary Fig. 6: Overview of the blended genome exome pipeline used in this study.** Library preparation, exome capture and sequencing workflow. Grey, shared steps; blue, exome capture arm; orange, PCR-free arm.
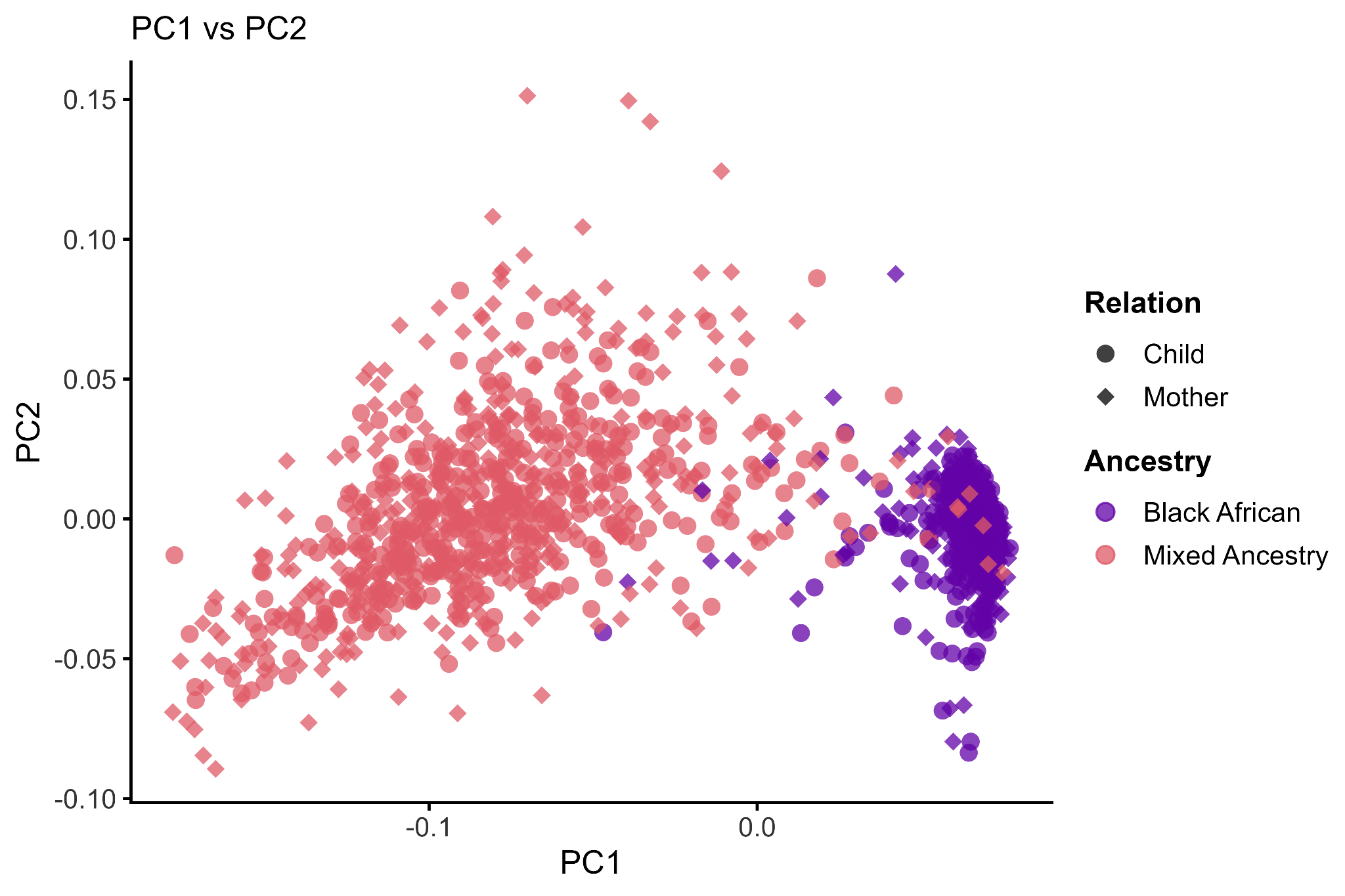

**Supplementary Fig. 7: Principal component analysis (PC1 vs PC2) of genetic ancestry for *n* = 843 child-mother dyads from the Drakenstein Child Health Study.** Each point represents an individual, coloured by self-reported ancestry (Black African = purple, Mixed Ancestry = pink) and shaped by relation to the child (circle = child, diamond = mother).

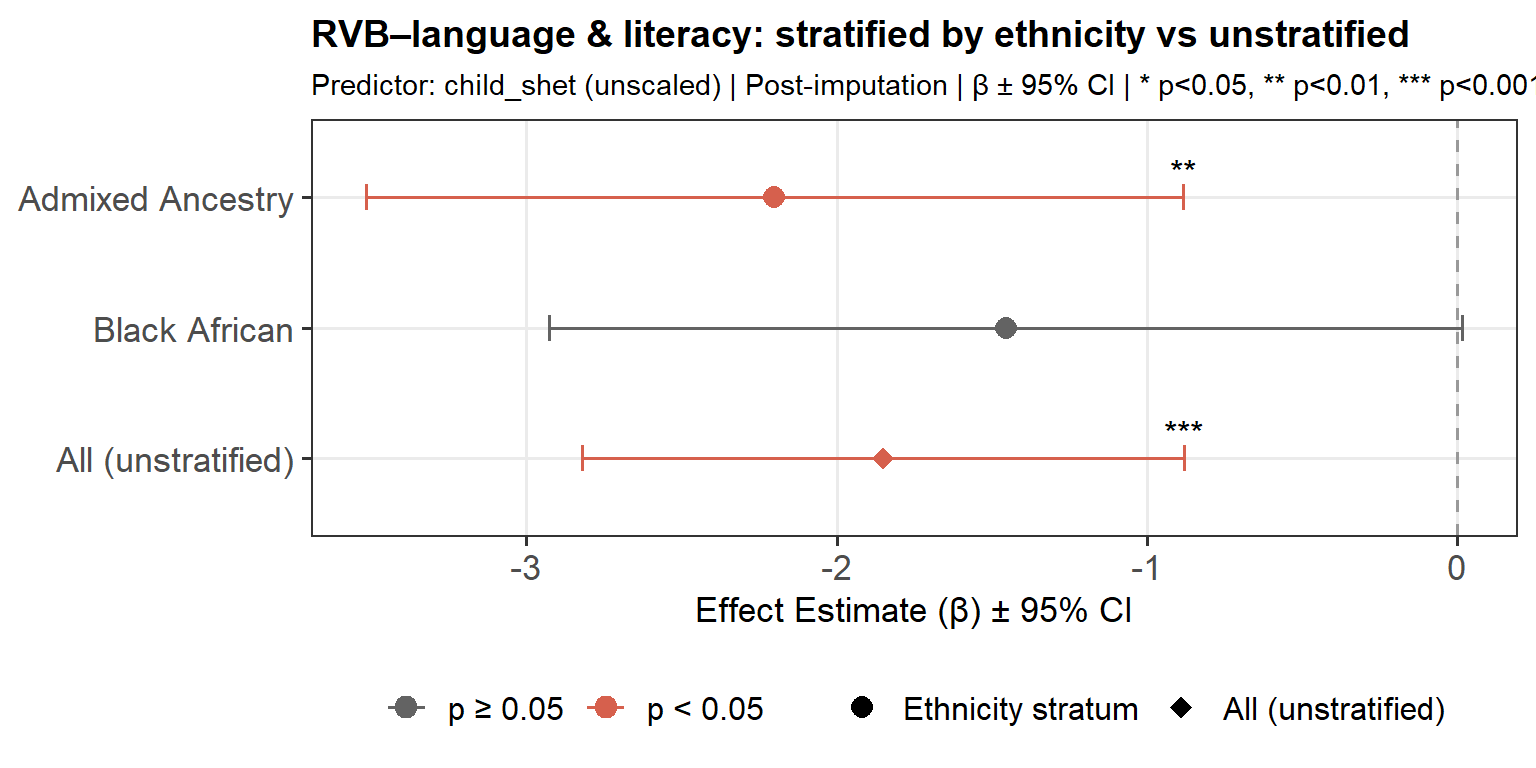

**Supplementary Fig. 8: Effect estimates of unstandardised child RVB_pLoF_ on ELOM emergent literacy and language stratified by ethnicity and unstratified.** Child age (months), sex, and PC1:10 were controlled for in the linear regression models. * *P* < 0.05, ** *P* < 0.01, *** *P* < 0.001.

### Supplementary notes

#### Supplementary note 1

The ELOM total score analysed here is the sum of five subdomains, which (unlike the WPPSI-IV_FSIQ_, a measure of cognitive performance alone) captures a broader range of underlying traits. To identify which of these subdomains, if any, drove the association between ELOM total scores and RVB_pLoF_, we regressed each subdomain on RVB_pLoF_ separately. All subdomains (except gross motor development) showed directionally consistent associations with RVB_pLoF_, though only three reached significance: cognitive and executive functioning (β = -1.13, 95% CI [-2.14, -0.12], *P* = 0.03), fine motor coordination and visual motor integration (β = -1.20, 95% CI [-2.17, -0.24], *P* = 0.02), and emergent language and literacy (β = -1.85, 95% CI [-2.82, -0.88], *P* = 1.96 × 10⁻⁴) (Supplementary Table 4).

Because emergent language and literacy showed the strongest association, we considered whether it might be confounded by differences in children's home language, which is associated with self-reported ethnicity in this cohort. Three lines of evidence argue against this. First, ethnicity was not significantly associated with the emergent language and literacy subdomain itself, so differences in language background do not appear to be driving scores on this measure. Second, the association between this subdomain and RVB_pLoF_ was directionally consistent and comparable in magnitude across both self-reported ethnicity groups, suggesting no meaningful effect modification (Supplementary Fig. 8). Third, RVB itself was not associated with ethnicity. Together, these rule out ethnicity and home language differences as a likely driver of the association between emergent language and literacy and RVB_pLoF_.

#### Supplementary note 2

In Malawsky et al.^7^, we observed heterogeneous genetic associations with cognitive performance; for instance, the effect of RVB_pLoF_ at the 5th percentile was 3.9-times greater than at the 95th percentile in children aged four years. To assess the potential presence of a similar pattern in the current study, we repeated the quantile regression analyses (R package *quantreg*^85^), modelling each outcome as a function of standardised RVB_pLoF_ with the same covariates as in the main linear models (age at testing, sex and the first ten genetic principal components). We used the 20th, 50th and 80th percentiles rather than the 5th, 50th and 95th because of our smaller sample. To test whether the association differed between percentiles, we calculated the difference between the estimates (20th vs 50th, 20th vs 80th and 50th vs 80th) within each bootstrap resample. The standard deviation of these differences was used as the standard error in a two-sided Z-test. Analyses were run on both the post-imputation and pre-imputation data. Here we report results on the imputed dataset, although the observed dataset showed similar results.

RVB_pLoF_ was negatively associated (*P* < 0.05) with ELOM total scores at the 50th and 80th percentiles but not at the 20th (Supplementary Fig. 2; β_20_ = -0.0795, 95% CI [-0.19, 0.03]; β_50_ = -0.0752, [-0.13, -0.02 ]; β_80_ = -0.1052, [-0.19, -0.02]), although the associations did not differ significantly between percentiles (*P_20–50_* = 0.94; *P_20–80_* = 0.69; *P_50–80_* = 0.43). RVB_pLoF_ was negatively associated (*P* < 0.05) with WPPSI-IV_FSIQ_ scores at the 20th and 80th percentiles but not at the 50th (*P_50_* = 0.05; Supplementary Fig. 2; β_20_ = -0.1025, 95% CI [-0.16, -0.05]; β_50_ = -0.0904, [-0.18, 0.00]; β_80_ = -0.1024, [-0.19, -0.01]), again with no significant differences between percentiles (*P_20–50_* = 0.79; *P_20–80_* = 1.00; *P_50–80_* = 0.80). While a substantial floor effect is less likely, we cannot rule out that a floor effect is making a heterogeneous lower-tail association appear homogeneous, and the limited sample size precludes the detection of moderate differences in effect size across the phenotype distribution.
